# Longitudinal effects of Roux-en-Y gastric bypass surgery (Part 1): effects explained by the magnitude of weight loss

**DOI:** 10.64898/2026.12.14.26370213

**Authors:** Maria Ryaboshapkina, Mårten Hammar, Taner Arslan, Husain A. Talukdar, Peter J. Greasley, Damla Etal, Maryam Clausen, Graham Belfield, Jonathan Cairns, Petr Volkov, Karl Nordström, Sara F. Hansson, Anna Bogstedt, Marcus Henricsson, Ingela Maxvall, Christine Wegler, Per Artursson, Rune Sandbu, Ida Robertsen, Line Kristin Johnson, Jens Kristoffer Hertel, Anders Åsberg, Rasmus Jansson-Löfmark, Shalini Andersson, Jøran Hjelmesæth, Ian Henry, Cecilia Karlsson

## Abstract

Bariatric surgery results in substantial metabolic improvements, but the relative contributions of weight loss and of other surgery-related mechanisms remain uncertain. We studied adults with severe obesity in the open, non-randomised COCKTAIL study for two years. Participants underwent matching caloric restriction and weight loss induced by 6-week very low energy diet (VLED), either alone or following Roux-en-Y gastric bypass (RYGB), followed by standard-of-care management. We classified each outcome as fully, partially, or not explained by weight loss based on whether the data best fit a model with weight loss, intervention, or both. This was a descriptive classification and did not imply causality. In Part I, we describe the effects explained by weight loss. Weight loss explained improvements in waist-to-hip ratio and glycaemic traits, including glucose, glycated haemoglobin A_1c_, insulin, C-peptide and HOMA2-IR, in participants with and without type 2 diabetes. In jejunum, weight loss was a minor component of variation compared to the RYGB procedure, and no jejunal mRNAs or proteins were fully explained by weight loss. In subcutaneous adipose tissue, weight loss explained reduced expression of pathways related to carbohydrate utilisation, Wnt signalling, oxidative stress, cell death, fibrosis and IL-12 signalling while pathways related to protein synthesis and DNA repair increased. The increase in protein synthesis was not accompanied by evidence of cellular stress related to protein misfolding. Several plasma markers of vascular permeability such as PAI and MMP9 decreased after RYGB, and these changes were explained by weight loss. Together, the pathway changes observed in adipose tissue and plasma were consistent with attenuation of hallmarks of biological ageing.

## Introduction

Although the metabolic benefits of bariatric surgery are well-documented^1–5^, it remains unclear which benefits are attributable to the substantial weight loss following surgery, and which may involve other surgery-related mechanisms^6,7^. Consequently, it is unclear which metabolic improvements could be achieved through sustained weight loss *per se*, regardless of which intervention induces the weight loss. In recent years, pharmacological treatments for obesity, including glucagon-like peptide-1 (GLP-1) receptor agonists and the dual glucose-dependent insulinotropic polypeptide (GIP)/GLP-1 receptor agonist tirzepatide, have demonstrated substantial and sustained weight loss, in some individuals approaching the magnitude of weight loss achieved with bariatric surgery^8,9^. These medications also achieve glucose lowering^10^, reduction of risk of cardiovascular and renal events^8,11–13^ as well as of certain cancers and respiratory diseases^14^. However, these effects are also described holistically, without drawing the distinction between the relative quantitative contribution of weight loss *per se* and of other consequences of GLP-1 or GIP receptor signalling.

Therefore, the debate about the effects of weight loss *per se* remains unresolved and has largely relied on rodent studies^15,16^. Clinical evidence is more limited and comes from studies with sequential weight loss, first by diet and then by bariatric surgery^17^, or studies comparing dietary and surgical interventions producing similar magnitude of weight loss^18,19^. However, matching both the magnitude and speed of weight loss between interventions is challenging to achieve and sustain in humans, particularly in the long term, because participants tend to underestimate their caloric intake^20^ and may not adhere to the dietary regimen^21^. By contrast, rodents represent a convenient experimental model with controllable food intake and weight loss. However, not all observations made in rodents can be translated to humans. For example, browning in adipose tissue has poor translatability due to both experimental factors in rodent research^22^ and biological differences between humans and rodents^23^. Therefore, rodent studies need to be complemented by human studies to identify metabolic changes attributable to weight loss *per se*, particularly over the longer term.

To address this knowledge gap, we analysed 2-year time course of metabolic and molecular changes in adults receiving treatment for obesity in the open, non-randomised COCKTAIL study (NCT02386917)^19,24^. The study was designed to disentangle effects attributable to weight loss from other effects of Roux-en-Y gastric bypass (RYGB) procedure. All participants first underwent a 3-week low-energy diet (LED), followed by RYGB with <800 kcal/day for 6 weeks or 6 weeks of an isocaloric very-low-energy diet (VLED). Participants in the RYGB group were slightly heavier with no other substantial differences between groups at baseline^19^. During the 6 weeks of VLED with our without RYGB, participants achieved a similar fat mass loss^19^. The changes in glycaemic traits and blood pressure were comparable during the first 6 weeks after VLED or RYGB and were attributed to weight loss^19^. By contrast, changes in major atherogenic lipids were greater in the RYGB arm despite matching fat mass loss and were attributed to the RYGB procedure^19^. However, matching weight loss between study arms is not the only way to disentangle the effects of weight loss after RYGB from other effects of the RYGB procedure. Here, we utilised variation in weight trajectories between the COCKTAIL study participants and extended the inference beyond the initial 6 weeks. Our approach was inspired by Tsonaka and Spitali^25^, with modifications for our research question. We evaluated three alternative models for each outcome (mRNA, protein, or clinical biomarker), using three sets of explanatory variables: (1) individual weight trajectories and intervention (RYGB or VLED), (2) intervention only, or (3) individual weight trajectories only. We compared the models to identify which of these three alternatives was most plausible given our observed data. Outcomes were classified as fully explained by weight loss when model 3 was most plausible, not explained by weight loss when model 2 was most plausible, and partially explained by weight loss when model 1 was most plausible. We would like to stress that the terms “explanatory variable” and “explained by” are descriptive and non-causal. They merely refer to the most plausible of these three models for a given outcome in the COCKTAIL study, i.e., to the covariate part X in Y ∼ X. We neither imply causality nor consider these three alternatives exhaustive.

To facilitate communication of the results, we split them into two manuscripts. Outcomes fully explained by weight loss are reported here, while the remaining outcomes will be reported in the companion manuscript.

## Results Concept

The participants underwent RYGB or VLED weight loss intervention (**Fig. 1a**). Body weight was monitored longitudinally (**Fig. 1b**). The participants provided plasma and subcutaneous adipose tissue samples for omics analyses before the start of the RYGB or VLED intervention and at up to five subsequent time points (**Table S1**). Jejunal biopsies were obtained only from participants undergoing RYGB and were analysed with the corresponding abridged single-arm form of the models. We separated outcomes that were explained (**Fig 1c**) and not explained (**Fig 1d**) by weight loss. Waist-to-hip ratio was a positive control known to decrease with both dietary and surgical weight loss^26^. Waist-to-hip ratio (**Fig. S1**), as well its components waist circumference and hip circumference, were explained by weight loss with our approach. We reported results at false discovery rate <1% for omics (**Data S1**) and <5% for clinical biomarkers.

**Fig. 1.**
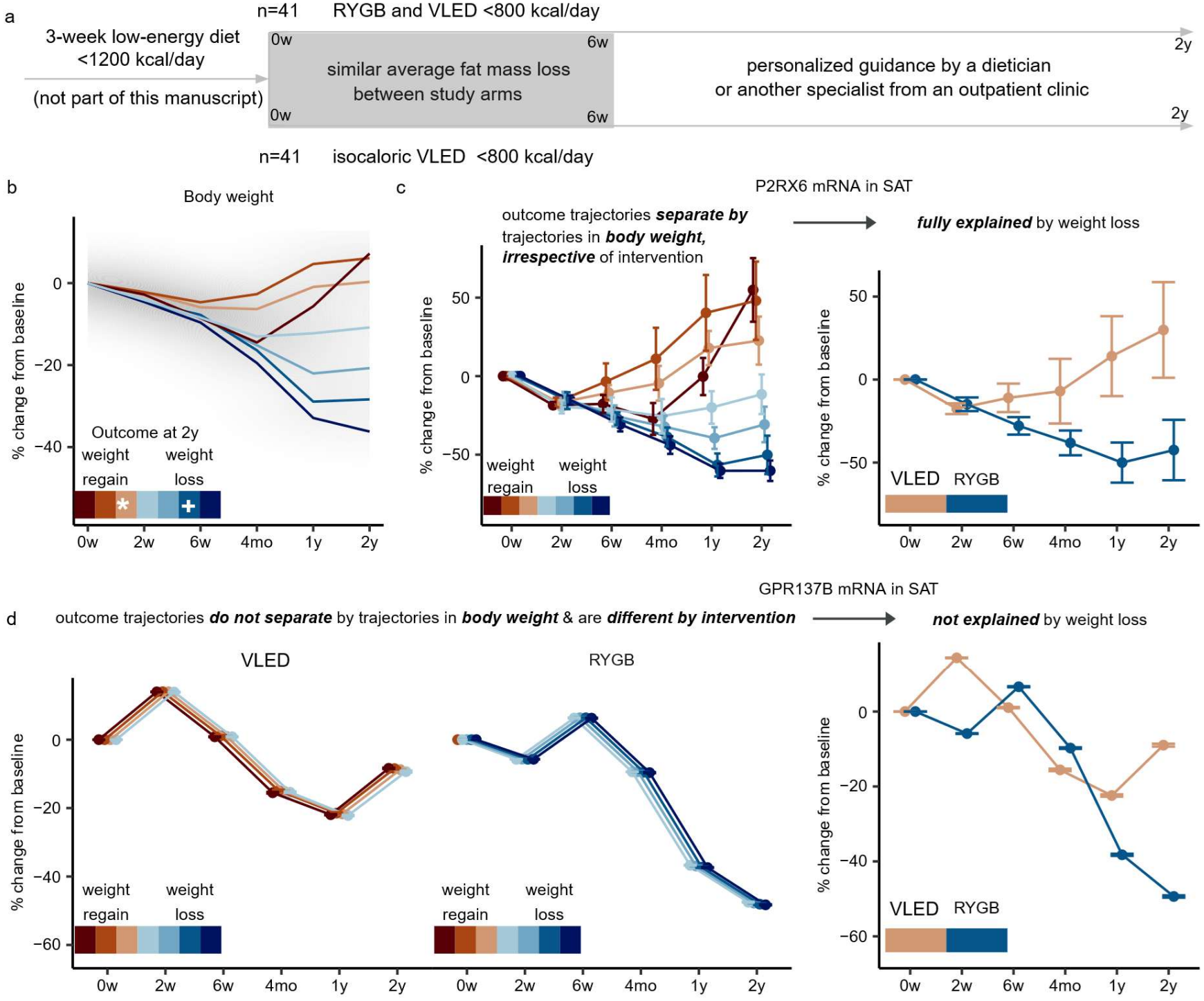
Individual heterogeneity of weight trajectories during the COCKTAIL study enabled separation of the longitudinal effects of Roux-en-Y gastric bypass surgery that were explained, and not explained, by weight loss. **a**. Schematic of the study design. **b**. Individual heterogeneity of weight trajectories was illustrated as the range of the observed changes over time (grey gradient in the background). Individual-level data could not be displayed due to privacy concerns. For visualisation, the underlying trajectories of individual participants were aggregated into seven groups using hierarchical clustering and shown as average per group. The groups contained 6 to 18 participants and were colour-coded by their weight outcome at 2 years. Three of the seven groups contained participants from both the VLED and RYGB arms. Per-arm average weight trajectories could be assessed by visually comparing the groups marked as * and + in colour legend. Group * was closest to the average of weight trajectories in the VLED arm calculated without data-driven grouping of participants, while group + was closest to the corresponding average in the RYGB arm. Representative examples of the effects of RYGB that were c. explained by weight loss and d. not explained by weight loss. These examples P2RX6 and GPR137B were drawn at random from the results of systematic analysis in subcutaneous adipose tissue (SAT). P2RX6 stands for purinergic receptor P2X 6 and GPR137B for G-protein coupled receptor 137B. mRNA was messenger ribonucleic acid, a template molecule for making the corresponding protein. The outcome trajectories of individual participants were plotted from the full model that incorporated both their dynamic changes of body weight and the intervention, RYGB or VLED (see Methods). The modelled trajectories were expressed as % change from baseline, averaged within each of the seven groups shown in Fig. 1b or within each study arm and presented as mean ± SD.

### Glycaemic traits

Weight loss fully explained the improvements in glycaemic traits after RYGB (**Fig. 2**), both in participants with and without type 2 diabetes (**Fig. S2** and **S3**). In parallel with reduction in circulating glucose levels, changes in carbohydrate utilisation occurred in subcutaneous adipose tissue. Specifically, enzymes performing glycosylation, i.e., enzymatic attachment of sugars to proteins, decreased in expression after RYGB, and these changes were explained by weight loss (**Fig. 3**).

**Fig. 2.**
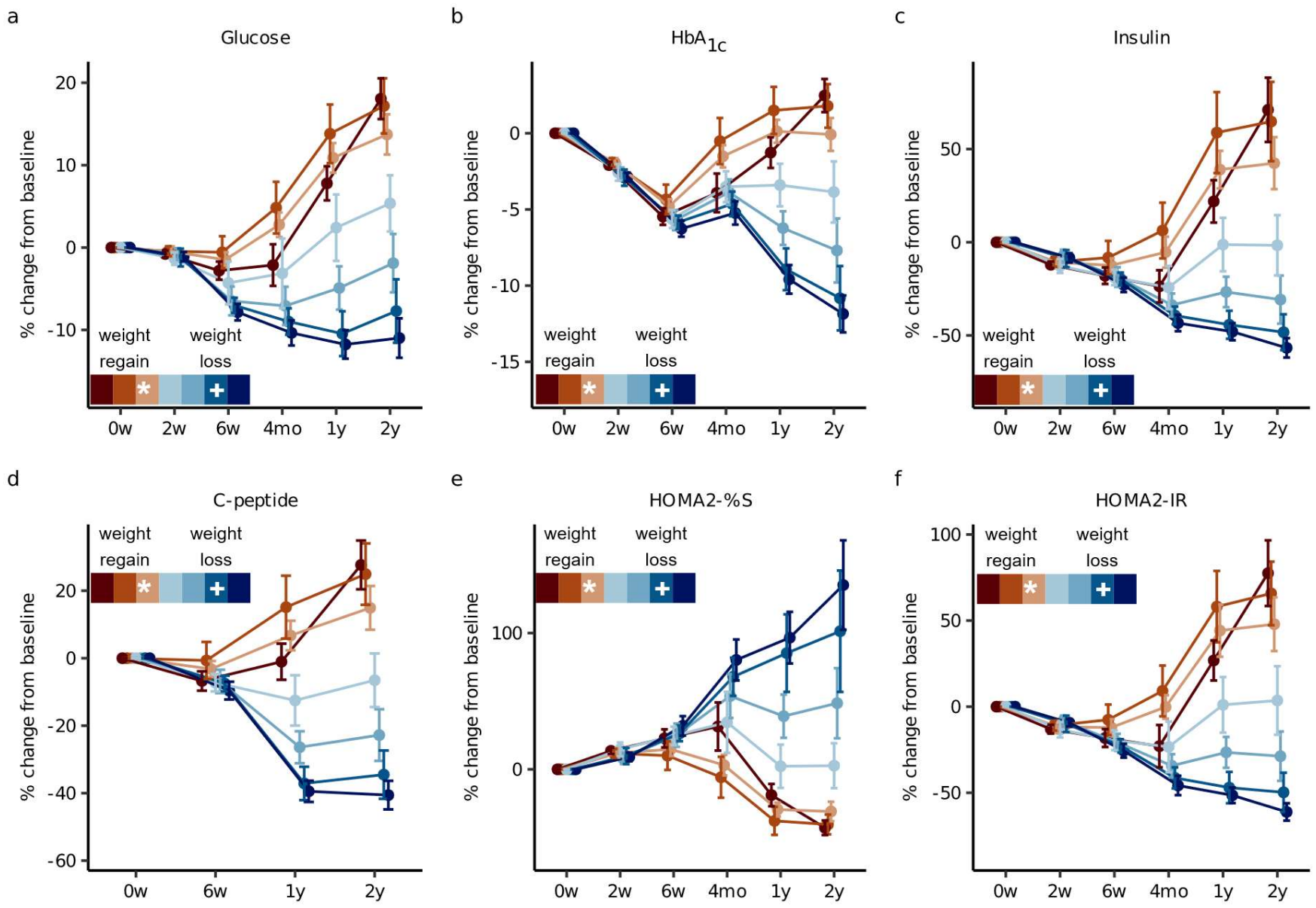
Weight loss explained the improvements in glycaemic traits after RYGB. **a.** Fasted glucose**. b.** Glycated haemoglobin A_1c_. **c.** Fasted insulin. **d.** C-peptide. **e.** Homeostasis Model Assessment estimate of insulin sensitivity (HOMA2-%S). **f.** Homeostasis Model Assessment estimate of insulin resistance (HOMA2-IR). The modelled trajectories of individual participants were expressed as % change from baseline, averaged within each of the seven groups shown in Fig. 1b and presented as mean ± SD. Per-arm average outcome trajectories could be assessed by visually comparing groups marked as * and + in the colour legend. Group * was closest to the average of weight trajectories in the VLED arm calculated without data-driven grouping of participants, while group + was closest to the corresponding average in the RYGB arm.

**Fig. 3.**
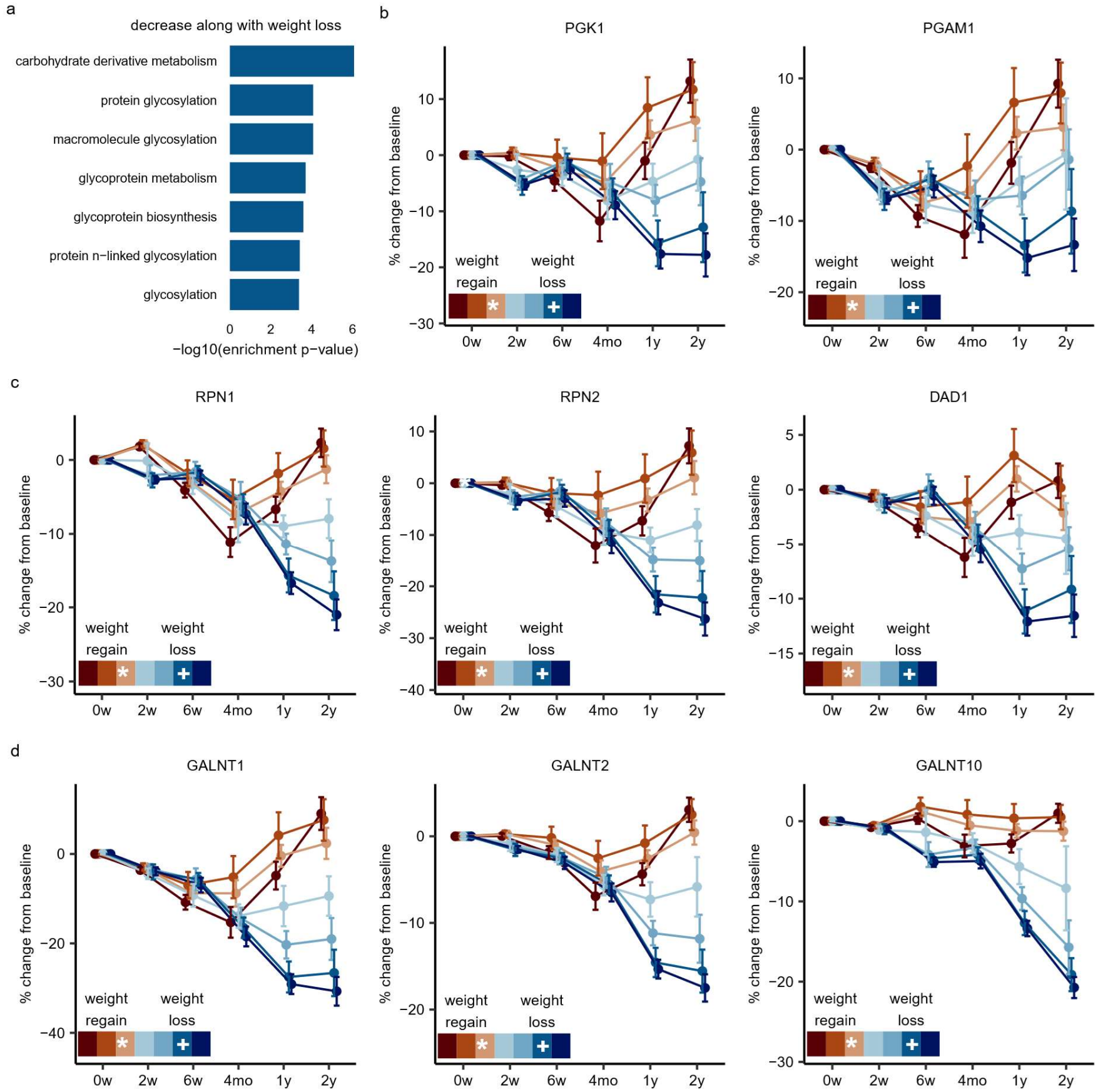
Weight loss explained the reduced expression of carbohydrate utilisation pathways in subcutaneous adipose tissue after RYGB. **a**. Pathways involved in carbohydrate utilisation. b-d. Representative examples of mRNAs participating in different granular aspects of carbohydrate derivative metabolism, that were selected at random among components of the pathway that were explained by weight loss. **b**. Glycolysis: PGK1-phosphoglycerate kinase 1; PGAM1 - phosphoglycerate mutase 1. **c**. Protein N-linked glycosylation: RPN1 - ribophorin I; RPN2 – ribophorin II; DAD1 - defender against cell death 1. d. Protein O-linked glycosylation: GALNT1, 2 and 10 - polypeptide N-acetylgalactosaminyltransferases 1, 2 and 10. The modelled trajectories of individual participants were expressed as % change from baseline, averaged within each of the seven groups shown in Fig. 1b and presented as mean ± SD. Per-arm average outcome trajectories could be assessed by visually comparing groups marked as * and + in the colour legend. Group * was closest to the average of weight trajectories in the VLED arm calculated without data-driven grouping of participants, while group + was closest to the corresponding average in the RYGB arm.

### Cellular damage

We observed a decrease in expression of cell stress and cell death pathways in subcutaneous adipose tissue after RYGB. By contrast, expression of DNA repair pathways increased. These changes were explained by weight loss (**Fig. 4**).

**Fig. 4.**
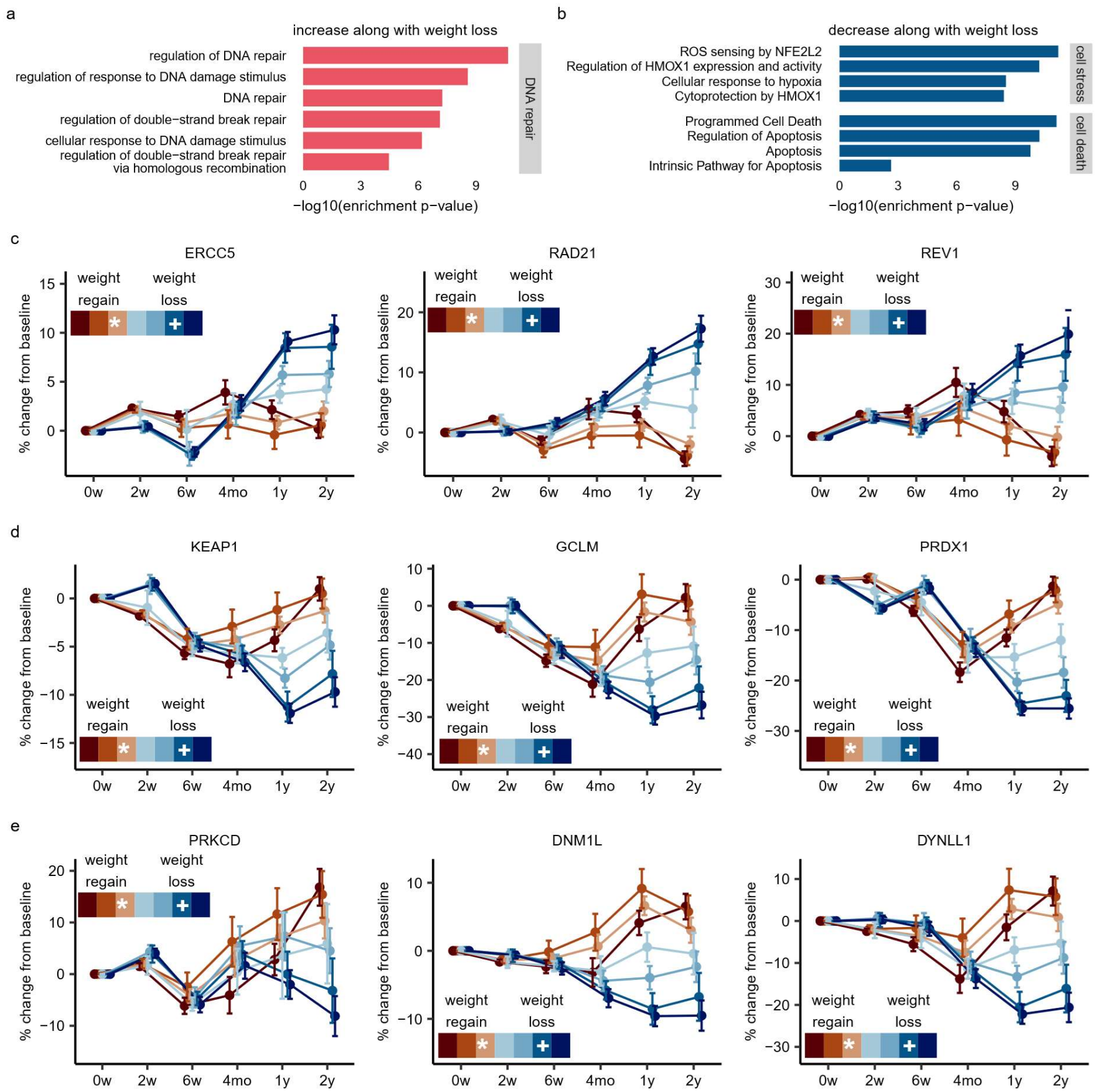
Weight loss explained the increase in expression of DNA repair pathways and the decrease in expression of cell stress and cell death pathways after RYGB in subcutaneous adipose tissue. **a.** DNA repair pathways. **b.** Cell stress and cell death pathways. **c-e.** Representative examples of mRNAs that were selected at random among components of the respective pathways that were explained by weight loss. **c.** DNA repair: ERCC5 - ERCC excision repair 5, endonuclease; RAD21 - RAD21 cohesin complex component; REV1 - REV1 DNA directed polymerase. **d**. Sensing of reactive oxygen species (ROS): KEAP1 - kelch like ECH associated protein 1; GCLM - glutamate-cysteine ligase modifier subunit; PRDX1 – peroxiredoxin 1. **e.** Programmed cell death: PRKCD - protein kinase C delta; DNM1L - dynamin 1L; DYNLL1 - dynein light chain LC8-type 1. The modelled trajectories of individual participants were expressed as % change from baseline, averaged within each of the seven groups shown in Fig. 1b and presented as mean ± SD. Per-arm average outcome trajectories could be assessed by visually comparing groups marked as * and + in the colour legend. Group * was closest to the average of weight trajectories in the VLED arm calculated without data-driven grouping of participants, while group + was closest to the corresponding average in the RYGB arm.

### Protein synthesis without evidence of misfolding

Transcription factors^27^ were overrepresented among expression changes that were explained by weight loss in subcutaneous adipose tissue (1.3-fold enrichment, Chi-squared test p = 0.001). Nine transcription factors were linked to the formation of mature adipocytes based on Reactome and Gene Ontology annotations and were preferentially expressed in mature adipocytes in human white adipose tissue^28^. Their mRNA levels increased after RYGB and were explained by weight loss (**Fig. S4**). Oestrogen receptor ESR1 and glucocorticoid receptor NR3C1 were among these nine transcription factors. Increased mRNA levels of ESR1 were unrelated to sex and were observed in both men and women. Increased mRNA levels of NR3C1 were unrelated to glucocorticoid medication. In contrast to the nine transcription factors with narrowly defined function, 88 transcription factors were annotated to the generic RNA polymerase II transcription pathway, i.e., enabled genomic DNA to be transcribed into messenger RNA, which is required for subsequent protein synthesis. Expression of generic transcription factors increased after RYGB and was accompanied by increased expression of related pathways that enable transcription and by protein synthesis pathways (**Fig. 5a**, examples in **Fig. S5-S7**). Increase in expression of protein synthesis pathways occurred in parallel with a decrease in expression of protein degradation pathways (**Fig. 5b**, examples in **Fig. S8-S9**). Active protein synthesis may cause excess of misfolded proteins relative to the capacity of the cells to mitigate it and may result in cellular stress, such as during ageing-associated diseases^29^. However, we observed no signs of excessive protein misfolding or aggrephagy, a pathway involved in the removal of misfolded or aggregated proteins. By contrast, expression of these stress-response pathways decreased after RYGB (**Fig. 5c**, examples in **Fig. S10**). All these changes were explained by weight loss and constituted the largest category of the results. Of 2,670 mRNAs explained by weight loss in subcutaneous adipose tissue (**Data S1**), 1,051 (39.4%) belonged to the processes shown in **Fig. 5**.

**Fig. 5.**
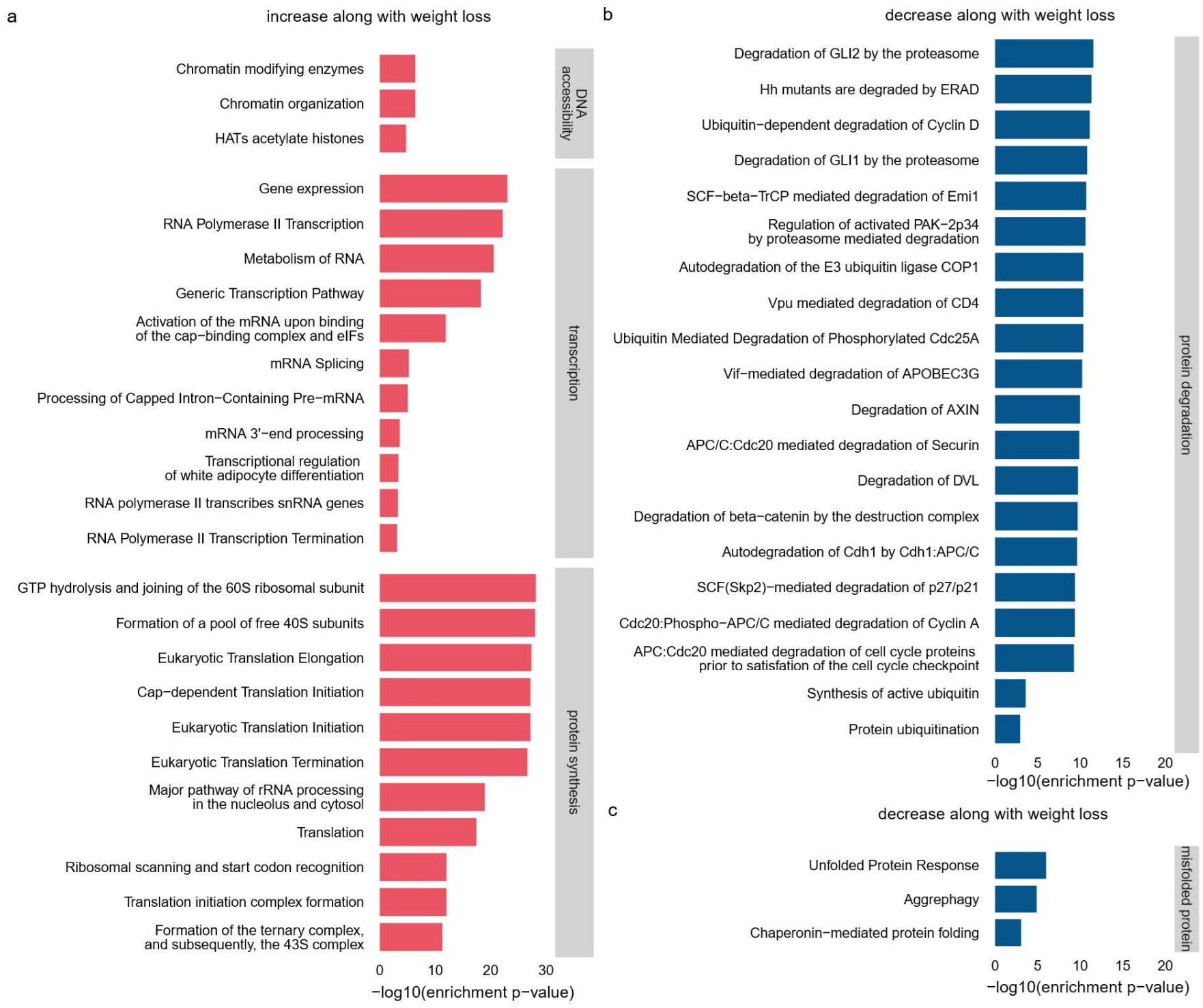
Weight loss explained the increased protein synthesis without evidence of protein misfolding in subcutaneous adipose tissue after RYGB. **a**. Pathways involved in the steps preceding protein synthesis - DNA accessibility, i.e., chromatin changes that make DNA more accessible or less accessible for reading and making messenger RNAs (transcription), transcription, processing of messenger RNA such as splicing – and protein synthesis itself, also known as translation. **b**. Pathways involved in protein degradation. **c**. Pathways reacting to and mitigating protein misfolding.

### Fibrosis and inflammation

Fibrosis-associated pathways such as collagen formation and canonical beta-catenin dependent Wnt signalling^30^ decreased in expression in subcutaneous adipose tissue after RYGB. These changes were explained by weight loss (**Fig. 6**) and included SPARC, a pro-fibrotic component of extracellular matrix that is known to decrease with non-surgical weight loss and increase with non-surgical weight gain^31^. Non-canonical Wnt signalling, an endogenous counteracting mechanism to canonical Wnt in adipose tissue^30^, decreased after RYGB and was explained by weight loss as well (**Fig. S11**).

**Fig. 6.**
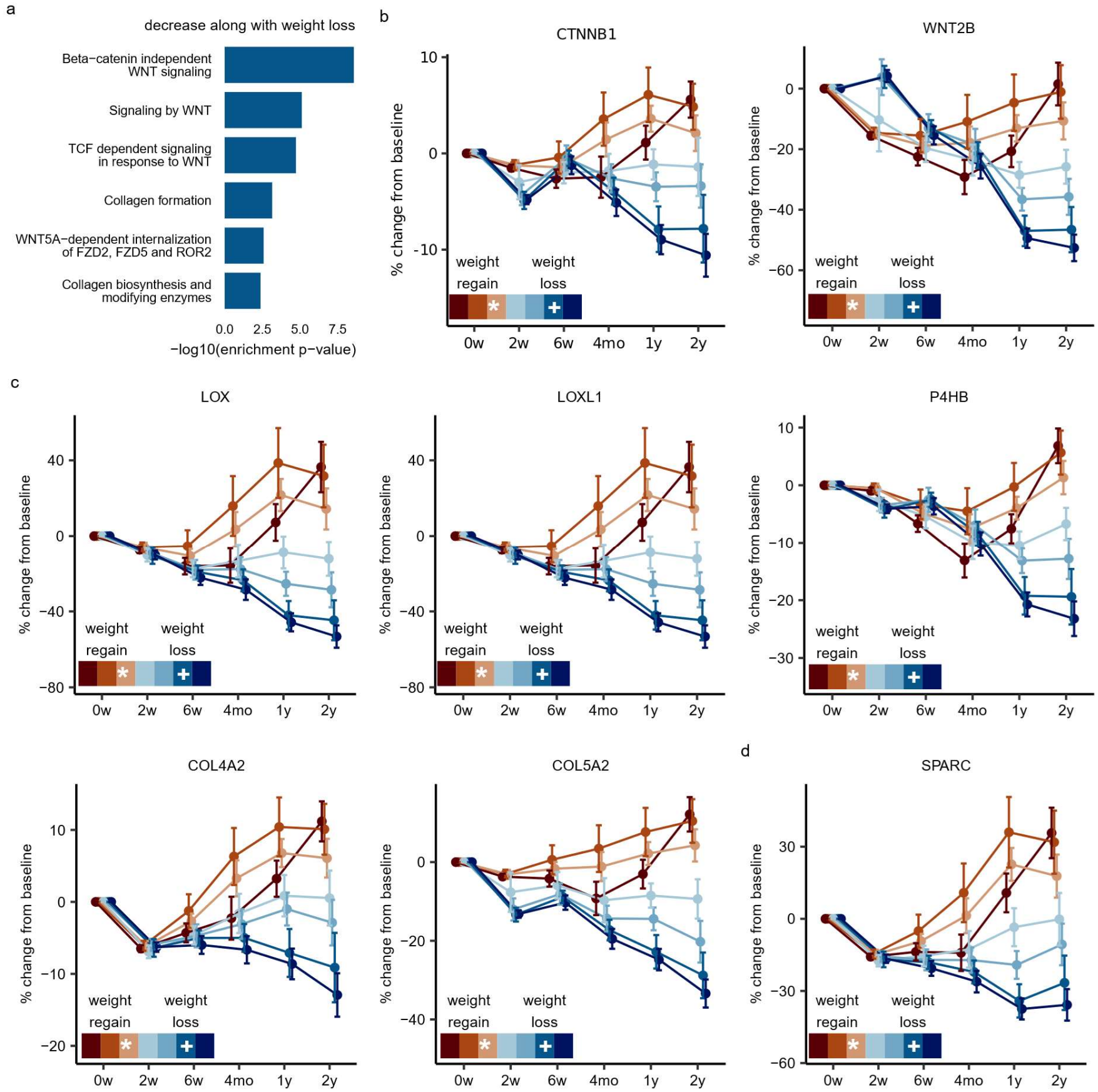
Weight loss explained the decrease in expression of Wnt signalling and extracellular matrix pathways in subcutaneous adipose tissue after RYGB. **a**. Pathway enrichment. b-d. Representative examples of mRNAs that were selected at random among components of the respective pathways that were explained by weight loss. **b**. Canonical Wnt signalling: CTNNB1 – catenin beta 1, also known as beta-catenin; WNT2B - Wnt family member 2B. c. Collagen formation: LOX - lysyl oxidase; LOXL1 - lysyl oxidase like 1; P4HB - prolyl 4-hydroxylase subunit beta; COL4A2 - collagen type IV alpha 2 chain; COL5A2 - collagen type V alpha 2 chain. **d.** Component of extracellular matrix in adipose tissue that was known to change with body weight: SPARC - secreted protein acidic and cysteine rich. The modelled trajectories of individual participants were expressed as % change from baseline, averaged within each of the seven groups shown in Fig. 1b and presented as mean ± SD. Per-arm average outcome trajectories could be assessed by visually comparing groups marked as * and + in the colour legend. Group * was closest to the average of weight trajectories in the VLED arm calculated without data-driven grouping of participants, while group + was closest to the corresponding average in the RYGB arm.

In contrast to fibrosis, inflammation-associated terms among the results of Reactome and Gene Ontology analyses (**Data S1**) were an artefact of pathway naming. Proteasome is a non-specific downstream element of NF-κB signalling, interleukin-7 signalling, interleukin-1 signalling and response to viral infection. These ontology terms were enriched based on proteasome components (**Fig. S8**) and were not supported by any specific components of the respective signalling cascades. Interleukin-12 signalling was an exception, with enrichment supported by specific pathway components (**Fig. S12**).

### Mitochondrial function

Weight loss explained the decrease in 199 mRNAs encoding mitochondrial proteins in subcutaneous adipose tissue after RYGB. Out of these, 113 mRNAs could be classified into more granular functional categories based on Gene Ontology including components of the electron transport chain such as cytochrome C. However, 86 of the 113 mRNAs (76%) had other functions beyond energy production, such as cell stress, cell death, protein folding or protein degradation (**Fig. S13**).

### Plasma proteomics

Weight loss explained the decrease in plasma levels of nine proteins after RYGB (**Fig. 7**). Reactome and Gene Ontology annotations did not reveal a common biological theme among these proteins. However, five of these nine proteins, PAI, t-PA, SELE, DLK-1 and leptin, have previously been shown to decrease following non-surgical weight loss (STEP-1 and STEP-2 trials at p < 0.001)^32^. PAI, t-PA, SELE, AZU-1, MMP-9 and ITGB2 have also been implicated in vascular responses to inflammation and regulation of vascular permeability^33–37^.

**Fig. 7.**
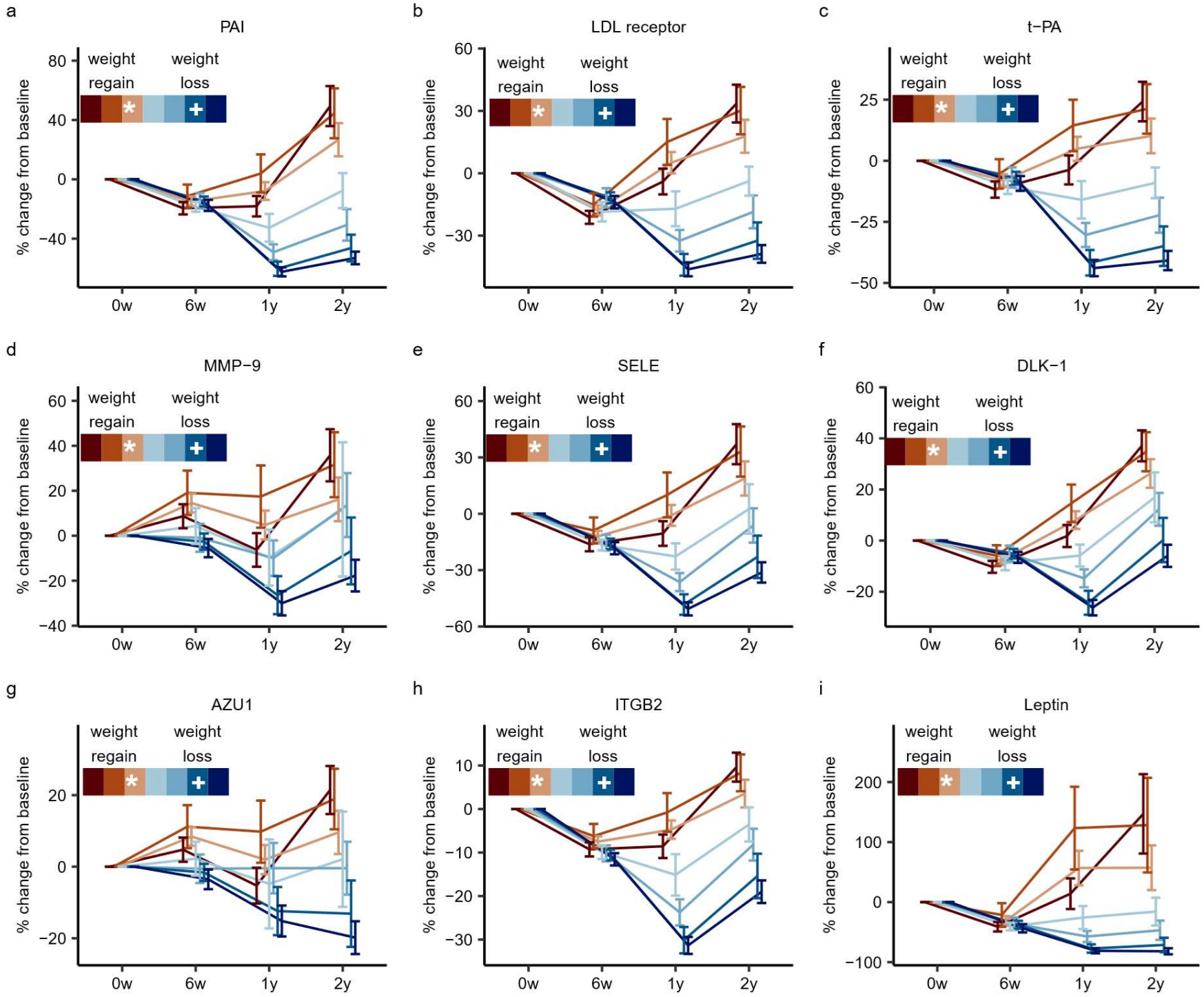
**Plasma protein changes explained by weight loss after RYGB**. **a.** PAI - Plasminogen activator inhibitor 1. **b**. Soluble extracellular domain of LDL receptor. **c.** t-PA - Tissue-type plasminogen activator. **d**. MMP-9 - Matrix metalloproteinase-9. **e.** SELE - E-selectin. **f.** DLK-1 - Protein delta homolog 1**. g.** AZU1 – Azurocidin. **h.** ITGB2 - Integrin beta-2. **i.** Leptin. The modelled trajectories of individual participants were expressed as % change from baseline, averaged within each of the seven groups shown in Fig. 1b and presented as mean ± SD. Per-arm average outcome trajectories could be assessed by visually comparing groups marked as * and + in the colour legend. Group * was closest to the average of weight trajectories in the VLED arm calculated without data-driven grouping of participants, while group + was closest to the corresponding average in the RYGB arm.

### Jejunum

Weight loss was a minor and never the only component of variation in jejunal mRNA and protein levels, as opposed to the RYGB procedure as the major component. No jejunal mRNAs or proteins were fully explained by weight loss at the FDR threshold <1%.

## Discussion

The key novelty of our study was that we disentangled changes attributable to weight loss after RYGB from other effects of the RYGB procedure. To our knowledge, this distinction has not previously been demonstrated on omics in the long-term.

Applying our approach, we observed that the changes in glucose, insulin, C-peptide, HbA_1c_, HOMA2-%S and HOMA2-IR closely followed the changes in body weight in the COCKTAIL study participants, both in participants with and without type 2 diabetes. Thus, our findings suggest that not only short-term^19^ but also long-term improvements in glycaemic traits after RYGB were attributable to weight loss *per se*. Our observations were consistent with the epidemiological study by Khunti et al.^38^, which included approximately 400,000 participants followed for seven years. The study excluded conditions associated with unintentional weight loss, such as cancer-related wasting. Khunti et al. found a dose-dependent association between weight change and the risk of incident type 2 diabetes. Greater weight loss was associated with lower risk, while greater weight gain was associated with higher risk. The association also remained after excluding participants who underwent bariatric surgery, supporting an association with weight loss *per se* rather than another surgery-related mechanism^38^. Similarly, weight loss showed dose-dependent association with reduction in HbA_1c_ in meta-analysis of clinical trial participants with type 2 diabetes who were followed for up to two years^39^. Reductions in HbA_1c_ were achieved by weight loss induced by diet, medication and bariatric surgery, and were not a surgery-related mechanism^39^. Our results were therefore consistent with published knowledge^38,39^ and current treatment guidelines that position weight management as an essential component of holistic treatment of type 2 diabetes in people with overweight or obesity^40^.

Beyond glycaemic traits, weight loss also modified markers of ageing. BMI and waist-to-hip ratio alone are sufficient to approximate the acceleration of biological ageing relative to the chronological age^41^. In our data, waist-to-hip ratio decreased with weight loss (**Fig. S1**). Adipose tissue is also considered a central organ for biological ageing, influencing ageing processes throughout the body^42^. It is therefore perhaps unsurprising that weight loss after RYGB in the COCKTAIL study explained reduction in hallmarks of ageing in subcutaneous adipose tissue and plasma. Ageing is characterized by a decreased expression of pathways related to protein synthesis, epigenetic regulation, transcriptional regulation and splicing, increased oxidative DNA damage and increased expression of fibrosis pathways^43^. After RYGB, these pathways changed in the opposite direction, and their changes were explained by weight loss. In plasma, several biomarkers of vascular permeability decreased with weight loss in the COCKTAIL study. This may be relevant to ageing, as increased vascular permeability, particularly in small vessels, is a hallmark of ageing^44^. Among these biomarkers, PAI decreased with weight loss. This is notable because PAI has been implicated not only in vascular ageing but also in lifespan. PAI loss-of-function is associated with longer life span in humans^45^ and mice^46^. Weight loss induced by GLP-1 receptor agonism^47^ and dietary interventions^48^ has also been associated with extended lifespan in mice. Together, these findings suggest that attenuation of ageing-related processes may be a general effect of weight loss *per se*.

### Limitations

We assessed an additive relationship between weight loss and other effects of RYGB because more complex models weren’t justified in the COCKTAIL study due to the short series with max. 6 time points per participant and limitations of cohort size. We made no assumptions about long-term caloric intake, the quality of weight loss such as fat vs lean mass loss, asymmetric magnitude or rate of effects of weight loss versus weight regain or non-additive relationships between weight loss and other effects of the RYGB procedure. However, these factors may be important and should be investigated in larger cohorts.

### Direction for future investigations

Wnt signalling^30^ and additional pathways related to cell shape (**Data S1, Fig. S15**) suggested potential changes in cell morphology in adipose tissue. However, these markers were insufficient to infer the exact nature of the potential morphology changes, which could be further investigated using approaches such as LipocyteProfiler^49^. Finally, we observed changes in some circadian rhythm pathways. However, samples were collected at varying times between morning and early afternoon, and effects of sampling time could therefore not be excluded. Moreover, a single omics sample per day was insufficient to assess circadian rhythms.

## Methods

### The COCKTAIL study

The COCKTAIL study (NCT02386917) was an open, non-randomised, controlled study including adult patients with a broad range of glucose tolerance values seeking treatment for severe obesity^24^. The study was performed at a single center, the Department of Endocrinology, Obesity and Nutrition, Vestfold Hospital Trust, Norway between 2015 and 2019. The study protocol, methods for collection of plasma and tissue biopsies, methods for collection of clinical biomarkers, baseline characteristics of the participants, clinical outcomes at 6 weeks and the effects of RYGB on gut microbiome and plasma metabolomics have been described previously^19,24,50^. Methods for acquisition of jejunal proteomics were also described previously^51^. The readers are referred to the respective referenced publications for details. The 3-week low energy diet period preceding the interventions and the cholecystectomy arm of the study are out of scope of this manuscript.

### Ethics

The study was conducted in accordance with the Declaration of Helsinki and the Good Clinical Practice guidelines of the International Council for Harmonisation. Participants provided written informed consent before participating in the study, which was approved by the Regional Committee for Medical and Health Research Ethics (Ref: 2013/2379/REK sørøst A) in Norway. Separating weight loss effects from other effects of RYGB procedure was a pre-specified objective according to the COCKTAIL study protocol^24^.

### Sample size

The COCKTAIL study was powered to address a pharmacokinetic primary endpoint, oral bioavailability of midazolam requiring at least 25 patients in each group.^24^. To ensure relevant assessments of the exploratory endpoints, inclusion of 40 patients in each group was planned. In addition, to prevent imbalance in the proportion of patients with normal glucose tolerance and T2D between treatment groups, we aimed to include at least 15 patients with T2D and at least 15 patients with normal glucose tolerance in each group. This manuscript presents unpowered exploratory omics analyses for which no a priori power calculations were performed. Sample sizes varied according to the availability of specific measurements (**Table S1**).

### Sample preparation for RNA-sequencing

Biopsies from subcutaneous adipose tissue and jejunum were prepared for RNA-sequencing. Biopsies were cut on dry ice (20-30 mg) for subcutaneous fat and (5-10 mg) for jejunum. Jejunum samples were directly transferred to a pre-cooled 2 ml microcentrifuge tube containing 100ul RNA protect tissue reagent (Qiagen) and were incubated for 2 hours, before transferring to a pre-cooled tube containing 1 stainless steel bead (Qiagen) and 400 ul lysis buffer (Beckman Coulter). 200ul Proteinase K (Beckman Coulter) was added, and the samples were lysed using a SamplePrep MiniG Homogenizer (Spex) at 1500 RPM for 1 minute (jejunum) or 2 minutes (subcutaneous fat) respectively. Subsequently, all samples were heat-treated at 37℃ for 25 minutes. Lysed samples were transferred from to a 96-well deep-well plate (Abgene) using a Biomek i7 automated liquid handling system (Beckman Coulter). RNA extraction was performed in the Biomek i7 (Beckman Coulter) with the RNAdvance tissue protocol (Beckman), eluting into a final volume of 40µL nuclease-free water (Invitrogen). The quantity and quality of RNA samples was assessed using the standard sensitivity RNA fragment analysis kit on a 96 well Fragment Analyzer (Agilent Technologies). The RNA Quality Number (RQN value), DV200, 18s/28s and gel images were studied on the fragment Analyzer (Agilent Technologies). Whilst variable RNA quality was observed across different sample types, samples with DV200 >50 were progressed. Twenty jejunum samples did not satisfy quality criteria and were excluded.

Transcriptomic samples were randomised to protect the comparisons of interest from technical sources of variability, predominantly plate-to-plate and spatial variability. We preferentially transferred whole columns at a time, as this maximised the speed of the robot and minimised the duration that samples spent at room temperature.

Jejunum samples were randomised column-wise. For subcutaneous adipose samples, we used a partial block randomisation strategy, using plate as a blocking factor. Within each of the experimental groups (RYGB or VLED), patients were split into consecutive groups that were assigned to plates. Then, within a plate, samples from the two experimental groups were interleaved – that is, columns alternated between RYGB and VLED. This procedure provided a good compromise, protecting against confounding effects whilst minimising the time that samples were at room temperature. We verified that sex and glucose tolerance status did not demonstrate a statistically significant association with plate, therefore minimising the risk that sex would be confounded with plate-to-plate variability.

After randomisation, the RNA samples were diluted to 50 ng final quantity/sample using a Fluent automated liquid handling system (Tecan). The Kapa RNA HyperPrep Kit with RiboErase (HMR) was used for reverse transcription, generation of double stranded cDNA and subsequent library preparation. Adapters from IDT were used for indexing, all of which was performed through automation on a Tecan fluent. All libraries were quantified with the 96-channel Fragment Analyzer (Agilent) using the standard sensitivity NGS kit (Agilent Technologies) and a smear analysis between 180 bp-2000 bp were selected for all samples. All samples were diluted to 20 nM based on the concentration and maximum fragment size using a Fluent automated liquid handling system (Tecan). Samples were pooled manually, and the concentration of the final pools (2 in total) were quantified using a Qubit fluorometer (ThermoFisher Scientific), using the DNA High Sensitivity kit (ThermoFisher Scientific), and the pool appropriate fragment size range (180 bp - 2000 bp) using the Fragment Analyzer, standard sensitivity NGS kit (Agilent Technologies).

### RNA sequencing

Pools were sequenced in four runs using the NovaSeq6000 (Illumina) S4 200 cycle sequencing kits (v1.5 for run 1-3 and v1 for run 4) with the XP workflow (XP-4 lane kits v1.5).

The pools were diluted to 0.9 nM (for run 2, 3 and 4) and 1 nM (for run 1) and 1% non-denatured PhiX was added. Both pools were loaded on the same flowcell on different lanes, and sequencing was performed with the following parameters: paired-end sequencing, 2 x 101 cycles with an average of 66 million reads per sample.

Adapter sequences as well as base calls with phred scores lower than 67 were filtered from the further analysis using NGMerge (v. 0.3)^52^. Next, for the purposes of quality control, libraries were aligned to the human genome using STAR (v. 2.7.2b)^53^. Quality control metrics were then collected from the aligned bam files using rna-seqc (v. 2.3.4)^54^ and summarised using multiqc (v 1.9)^55^. Next, transcript-level read counts were quantified using salmon (v. 1.1.0)^56^ and summarised into gene-level counts using tximport (v. 1.12.3)^57^. Human genome (GRCh38) and transcriptome annotations were downloaded from Ensembl v. 100^58^.

### Multiplex analysis of plasma protein biomarkers using Proximity Extension Assay technology

Plasma samples were profiled with the panels Target 96 Cardiovascular III [V.6113] and Target 48 Cytokine [V.932005] (Olink Proteomics, Uppsala, Sweden). Controls were included in each run as recommended in the user manual. The assays were performed with qPCR readout according to kit manufacturers manual. Instrument readings were imported to the Olink NPX Signature software where QC and normalisation was performed. Data from the Cardiovascular panel were recorded as Normalized Protein eXpression (NPX), an arbitrary unit in log2-scale, whereas data from the Target 48 Cytokine Panel were recorded in pg/mL.

### C-peptide measurements

C-peptide in EDTA plasma was analysed using the U-PLEX® Metabolic Group 1 (K151ACL-1) assay from Meso Scale Diagnostics Llc, according to the kit instructions. Briefly, plasma samples were diluted 4-fold in the metabolic assay working solution. Calibration samples were prepared according to manufacturer instructions. The diluted plasma samples and calibration samples were applied in duplicate to the wells of the coated MSD plate and incubated for 2 hours followed by 1 hour incubation of the Sulfo-tag conjugated antibody. Each well was washed between each step. MSD gold B buffer was applied prior to reading the plate using Quick Plex with software Methodical mind. A 4-parametric curve fit was used for quantification. The analysis was approved by the performance of sample duplicates, calibration samples as well as quality control samples at 3 levels using predefined acceptance criteria (≤20% CV of all plates and ≤20% bias from qualification data). Synthetic human C-peptide was used as standard for the calibration curve.

### Identification of outcomes that were explained by weight loss

The main analysis included the entire intention-to-treat population. This choice was not related to causal inference, which we did not aim for or attempt. Instead, participants who deviated from the protocol contributed additional variation in body weight, which was informative for our analysis. The aim of our analysis was to identify the effects of RYGB that could vs could not be explained by weight loss (**Fig. 1c** vs **1d**). To this end, we estimated three nested mixed effect linear models for each outcome variable.

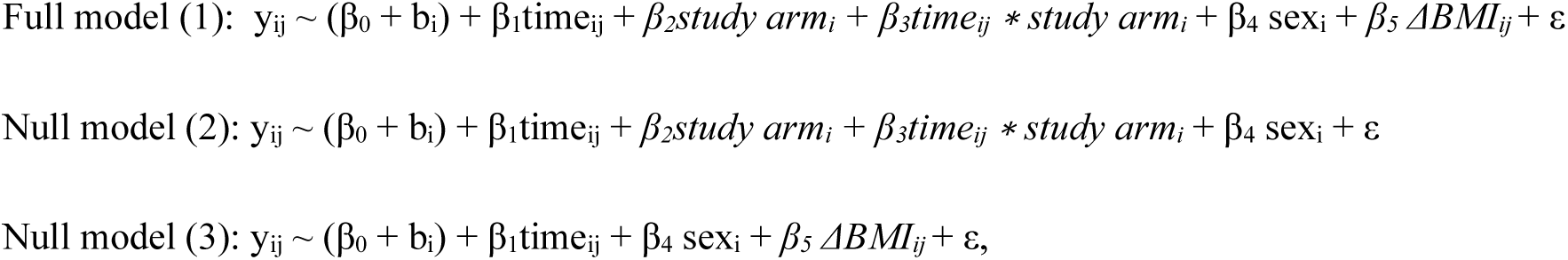

Where y was an approximately lognormal outcome variable (mRNA levels subjected to variance-stabilising transformation, protein measurements on log2 scale, clinical biomarkers on log2 scale); subscript “i” indicated participant “i” and the subscript “j” indicated the time point “j”; β0 was the average baseline value of the outcome variable (fixed effect) with participant-specific offset by b_i_ for participant i (random effect); β1 was the vector of coefficients for the average changes in outcome at 2 weeks, 6 weeks, 4 months, 1 year and 2 years (fixed effects); β_2_ was the average difference between outcome measurements in the RYGB vs VLED arm (fixed effect); β_3_ was the vector of coefficients for the average difference between the outcome measurements of RYGB and VLED arms at the specific time points (fixed effects); β_4_ was the average difference in outcome measurements between men and women (fixed effect); β5 was the contribution of weight change from baseline per 1 kg/m2 at the time point j (participant-specific trajectories included as fixed effect); and ε denoted residual variability in the outcome that was not explained by the model.

Jejunal proteomics and RNA-sequencing were collected only within the RYGB arm, and required an abridged form of the models:

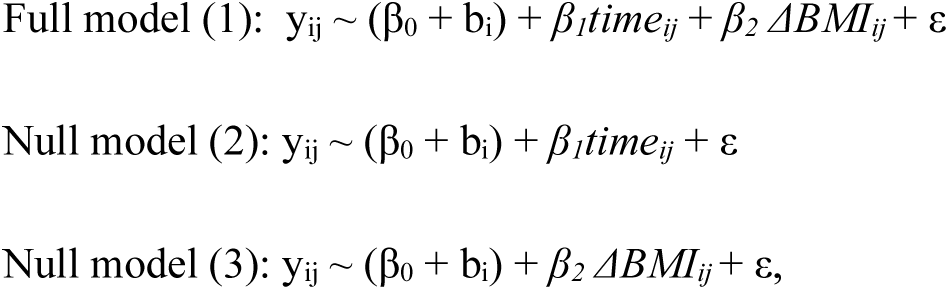

Where β_1_ was the vector of average effects of RYGB surgical procedure on the outcome measurement at the time j elapsed after the surgery (fixed effect). Analysis in jejunum was not adjusted for sex due to limited sample size (single arm) and lack of segregation of jejunal transcriptomics and proteomics profiles by sex on exploratory 2-dimensional data projections.

All mRNAs with average levels above 1.5 transcript per million were included in the analysis in each tissue. Proteins with at most 10% missing values were retained in the analysis because we applied a more complex and sensitive model than the usual case-control analysis. Missing protein intensities were imputed with sequential imputation method^59,60^. In total, we assessed 17,084 mRNAs in subcutaneous adipose tissue, 14,394 mRNAs and 4,889 proteins in jejunum and 123 OLINK proteins in plasma (some proteins were measured by multiple assays). For each outcome, both null models were compared to the full model using likelihood ratio test (LRT). Accordingly, p-values from each likelihood ratio test (1 vs 2 and 1 vs 3) were adjusted for multiple testing using Benjamini-Hochberg False Discovery Rate (FDR) method. FDR control was applied per omics type, i.e., separately for RNA-sequencing on subcutaneous adipose tissue, separately for plasma proteomics etc.

LRT (1 vs 2) was used to identify outcomes that tightly covaried with the weight trajectories of individual participants and for which omitting the weight trajectories decreased model likelihood. Such outcomes were explained by weight loss if LRT (1 vs 2) was significant at FDR < 1% for RNA-sequencing and proteomics and at FDR < 5% for clinical biomarkers.

At the same time, LRT (1 vs 3) was used to rule out outcomes with non-negligible additional effects of RYGB on top of weight loss. Non-weight-effects were deemed negligible with LRT (1 vs 3) p-value > 0.01 for RNA-seq and proteomics and p > 0.05 for clinical biomarkers.

### Visualisation

Weighted sum of the covariates was calculated for each participant i at each time point j (βX_ij_ without ε, where β vector of coefficients and X_ij_ matrix with covariates). These weighted sums for all participants over the entire time course constituted model predictions. Predictions were plotted from the full model (1) to facilitate consistent comparative illustration of weight loss vs other effects of RYGB throughout both manuscripts in this series. The predictions were converted to % change from baseline on the linear scale, defined as (2^βX_ij_ – 2^βX_i 0week_) *100%/ 2^βX_i 0week_, to improve interpretability for a clinical readership. Although this is an approximation, particularly for low-abundant mRNAs, it was considered acceptable to facilitate communication of the results. mRNA names were specified according to the Human Gene Nomenclature Committee guidelines^61^. OLINK protein names were written as provided by the vendor. We used a purely descriptive approach and did not predict outcomes beyond the observed data. Grouped outcome trajectories may therefore appear uneven and more variable at later time points, when fewer participants contributed data (**Table S1**).

### Rationale and limitations of the modelling approach

We evaluated a simple additive linear relationship between the effects of the intervention (RYGB vs VLED) and the magnitude of weight changes on the outcomes. The available data did not support reliable estimation of more complex models. Therefore, our approach should be viewed as a pragmatic approximation, supported by quality control to ensure its reliability (next section).

Changes in BMI and changes in body weight were highly correlated (>0.9) and, from a modelling standpoint, carried the same information. However, changes in BMI had smaller absolute values than changes in weight (kg/m^2^ vs kg), which was more favourable for finding stable solutions for the models (1-3). We included within-participant changes in BMI as a fixed effect and did not model autocorrelation between consecutive BMI measurements due to limitations of cohort size. Consequently, standard errors for the coefficient estimates may be imprecise. To mitigate this limitation, the entire time series was evaluated at once. This also limited multiple testing to two likelihood ratio tests per outcome. In addition, the predicted individual outcome trajectories from (1) were summarised as mean ± SD across participants and not as point estimates ± SE for the specific coefficients. Finally, outcomes were predicted only while the weight trajectories were observed. Missing body weight measurements were not imputed.

RNA-sequencing counts follow negative binomial distribution and can be modelled with negative binomial mixed effect regression. Likelihood ratio tests between such models evaluating the profile hypothesis, i.e., the entire time course of one treatment vs the other at once, showed near-nominal false discovery rate, even with a moderate sample size (n 40-60) and without borrowing information across mRNAs^25^. However, negative binomial mixed effect regression models converged only for 85% mRNAs in subcutaneous adipose tissue. So, instead, we subjected counts to variance-stabilising transformation^62^. The resulting data was approximately lognormally distributed with standard deviation approximately independent of the mean and could be analysed with simpler linear mixed effect regression.

### Quality control of the models

Technical quality control was conducted to ensure that there were no issues that could affect conclusions from the analysis. Diagnostics of model residuals were performed on a randomly drawn subset of 20 mRNAs in subcutaneous adipose tissue. The weight trajectories could be reasonably approximated as linear for most participants except those who experienced weight regain from 4 months (dark brown line in **Fig. 1b**). We verified that modest collinearity between long-term non-weight effects of RYGB and the weight trajectories wasn’t of practical consequence by performing stability analysis with perturb^63^ for a subset of the outcomes related to key conclusions from the study (waist-to-hip ratio, glucose, insulin, HbA_1c_) and several mRNAs in subcutaneous adipose tissue that were drawn at random from the results of systematic analysis (ABCA1, BAG3, HSPA5, LEP, NR3C1, VLDLR). Measured mRNA levels agreed with predicted mRNA levels and sign error was low (**Fig. S14**). The results of main analysis were consistent with negative binomial mixed effect regression models estimated from raw counts with offset by natural logarithm of library size (**Fig. S14)**.

### Sensitivity analyses

The main analysis was conducted in the intention-to-treat population. We performed sensitivity analyses without patients who did not adhere to the diet protocol for all omics and clinical biomarkers, without patients who took glucocorticoid medication at any study visit for the glucocorticoid receptor NR3C1 mRNA, separately in men and in women for the oestrogen receptor ESR1 mRNA, separately in participants without diabetes and in participants with diabetes with additional adjustment for anti-diabetic medications for glucose, HbA_1c,_ insulin, C-peptide, HOMA2-%S and HOMA2-IR. The results were consistent between the main and the sensitivity analyses.

### Pathway enrichment

Enrichment analyses with the Gene Ontology^64,65^ and Reactome^66^ terms were performed using AmiGO 2^67^ and PANTHER^68,69^. Gene Ontology term enrichment was the main analysis. Reactome pathway enrichment was used as a sensitivity analysis to verify that the observed biological themes were supported by two independent ontologies and were not artefacts of pathway naming. Gene Ontology and Reactome analyses produced consistent results and were used interchangeably in figures, depending on which provided the most concise visualisation.

### Validation programming

The main and sensitivity analyses described above were performed by the main analyst. Other co-authors independently applied traditional approaches, followed by pathway enrichment using clusterProfiler at FDR 5%^70^. Traditional paired-sample differential expression analyses were performed after vs before RYGB using DESeq2^71^ with participant as a covariate in adipose tissue and using limma^72^ with “duplicateCorrelation” function in jejunum. Validation analysis with DESeq2 was run with minReplicatesForReplace =Inf and without calling the lfcShrink(type = “apeglm”) routine and was thereby unaffected by the bug reported by Kamholtz^73^. The traditional analyses did not distinguish between effects of RYGB that were explained and not explained by weight loss. However, they confirmed that mRNAs and pathways identified in the main analysis changed after RYGB. Changes were larger at 2 years, when average weight loss in the RYGB arm was maximal or had plateaued, than at 6 weeks, when weight loss was still minimal (**Fig. S15**).

## Software

Main analysis and the sensitivity analyses in different subsets of participants were performed in R version 4.0.2^74^ using lme4^75^. Additional sensitivity analyses and validation programming were performed with DESeq2^71^, GLMMadaptive^76^ and limma^72^. Figures were made with ggplot2^77^.

## Data availability

Due to Norwegian law, participant-level data cannot be publicly deposited. Access to de-identified data and metadata may be reviewed by the COCKTAIL Steering Committee and granted upon a reasonable request. Requests must be within the scope of informed consent and approved by the Regional Committee for Medical and Health Research Ethics (REK sørøst A, Norway). The applications must be submitted in partnership with the principal investigator Professor Jøran Hjelmesæth. **Data S1** contains summary statistics for the results presented in this manuscript.

## Author contribution statement

Conceptualization: P.A., R.S., L.K.J., J.K.H., A.Å., S.A., J.H., C.K.; Methodology: M.R., T.A., P.J.G., J.C., P.V., R.S., L.K.J., J.K.H., A.Å., R.J.-L., J.H., C.K.; Software: M.R., Må.H., T.A., H.A.T., K.N., C.W., I.H.; Validation: Må.H., T.A., H.A.T., I.H.; Formal Analysis: M.R., Må.H., T.A., H.A.T., J.C., K.N., C.W.,I.H.; Investigation: P.J.G., D.E., M.C., G.B., J.C., P.V., K.N., S.F.H., A.B., Ma.H., I.M., C.W., R.S., I.R., L.K.J., J.K.H., A.Å., R.J.-L., J.H., C.K.; Resources: D.E., M.C., G.B., J.C., P.V., K.N., S.F.H., A.B., Ma.H., I.M., C.W., A.Å., J.H., I.H.; Data Curation: M.R., T.A., H.A.T., K.N., S.F.H., A.B., Ma.H., I.M., C.W., R.S., L.K.J., J.K.H., C.K.; Writing – Original Draft Preparation: M.R., Må.H., T.A., D.E., M.C., G.B., J.C., P.V., K.N., S.F.H., A.B., Ma.H., I.M., I.H., C.K.; Visualization: M.R.; Supervision: R.S., L.K.J., J.K.H., A.Å., R.J.-L., S.A., J.H., I.H., C.K.; Project Administration: G.B., P.V., S.F.H., I.H., C.K.; Funding Acquisition: G.B., S.F.H., A.Å., R.J.-L., S.A., J.H., C.K. All authors reviewed the manuscript and approved submission.

## Acknowledgements

We thank the COCKTAIL study participants for their kind contribution to this research. We would like to thank the staff of the Department of Endocrinology, Obesity and Nutrition, Vestfold Hospital Trust, Norway for conducting the COCKTAIL study and the AstraZeneca Scientific Computing Platform for providing the computational resources to perform this analysis. We gratefully acknowledge Hege Christensen for her contributions to the design and conducting of the COCKTAIL study. We would like to thank our former AstraZeneca colleague Chanchal Kumar for administrative support.

## Declaration of the use of AI in the writing process

The manuscript was written by the authors and subsequently revised for simpler language, better grammar and spelling using Microsoft Copilot, with full control and oversight by M.R. The analyses were performed and figures were made with conventional statistical programming by the authors, without any AI involvement.

