## Supplemental figures for "Longitudinal effects of Roux-en-Y gastric bypass surgery (Part 1): effects explained by the magnitude of weight loss"

**Table S1**. **Number of participants who contributed samples for omics analysis in the COCKTAIL study.** Numbers of participants were entered per study arm (RYGB arm – VLED arm). The sample sizes varied between measurements and were indicated as the number of samples that passed technical quality control. Empty cells indicated that the measurements were not acquired for that specific omics type at that specific visit. Adipose tissue was subcutaneous adipose tissue.

| | **Jejunum** | | **Adipose** | **Plasma** | |
| --- | --- | --- | --- | --- | --- |
| | **RNA-seq** | **Proteomics** | **RNA-seq** | **OLINK** | **Clinical biomarkers** |
| 0 week (surgery visit) | 38 - 0 | 37 - 0 | 41 - 41 | 40 - 41 | 41 - 41 |
| 2 weeks | | | 38 - 39 | | 38 - 39 |
| 6 weeks | 19 - 0 | 35 - 0 | 38 - 38 | 38 - 38 | 38 - 39 |
| 4 months | | | 36 - 36 | | 37 - 37 |
| 1 year | | | 36 - 35 | 34 - 34 | 36 - 35 |
| 2 years | 24 - 0 | 29 - 0 | 32 -30 | 34 - 30 | 34 - 30 |

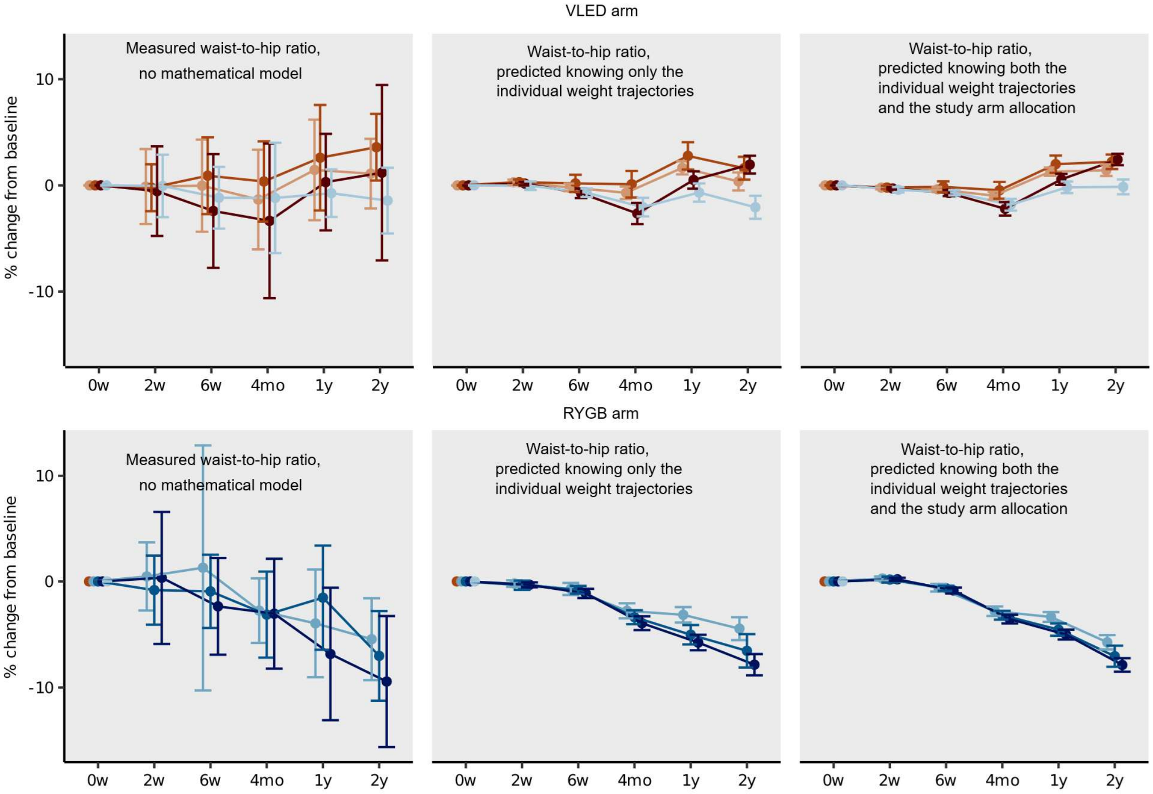


**Fig. S1. "Weight loss explained" means that a participant’s weight trajectory alone was sufficient to predict their changes of an outcome (mRNA, protein, clinical biomarker etc.) over time.** Knowing the participant’s study arm did not bring the predicted values any closer to the measured values of the outcome variable. This concept was exemplified on the waist-to-hip ratio outcome. The measured and modelled waist-to-hip trajectories of individual participants were expressed as % change from baseline, averaged within each of the seven groups shown in **Fig. 1b** and presented as mean ± SD. Groups with insufficiently large number of participants within arm were omitted from display to minimise privacy risk.

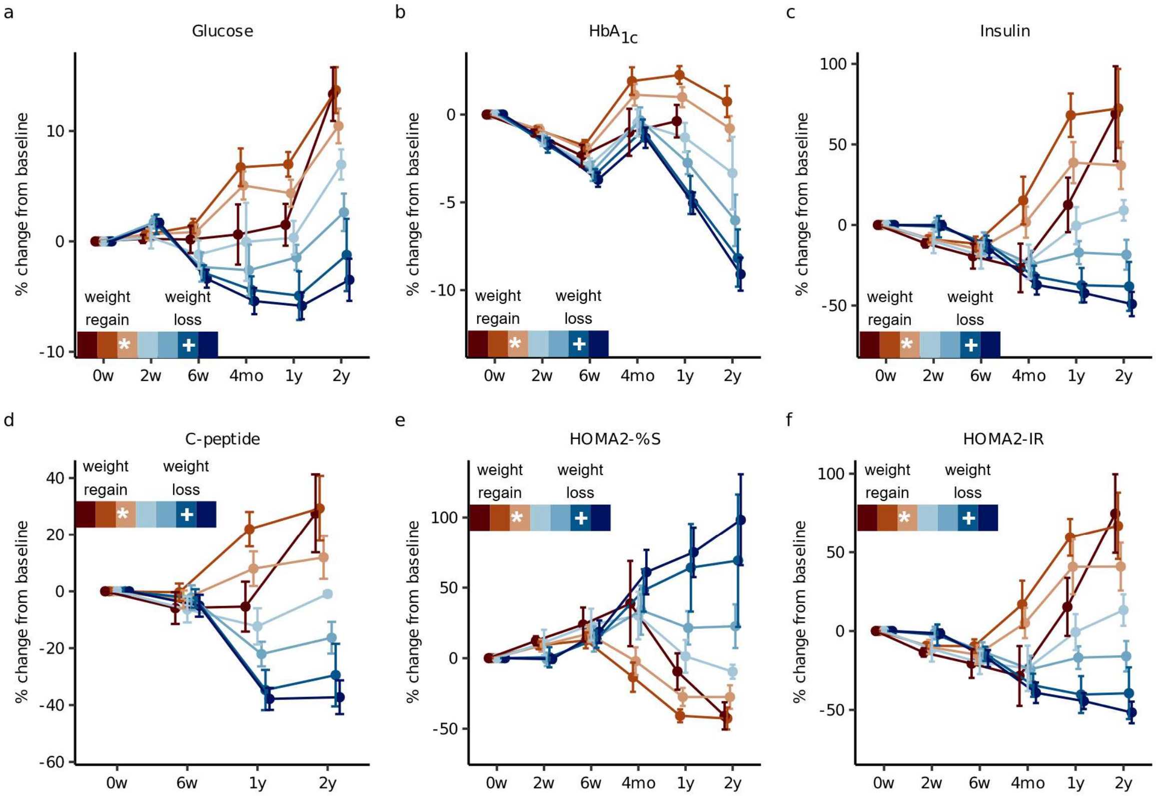


**Fig. S2. Weight loss explained the improvements in glycaemic traits following RYGB in participants without type 2 diabetes.** **a**. Fasted glucose. **b**. Glycated haemoglobin $A_{1c}$. **c**. Fasted insulin. **d**. C-peptide. **e**. Homeostasis Model Assessment estimate of insulin sensitivity (HOMA2-%S). **f**. Homeostasis Model Assessment estimate of insulin resistance (HOMA2-IR). The modelled trajectories of individual participants were expressed as % change from baseline, averaged within each of the seven groups shown in **Fig. 1b** and presented as mean ± SD. Per-arm average outcome trajectories could be assessed by visually comparing groups marked as * and + in the colour legend. Group * was closest to the average of weight trajectories in the VLED arm calculated without data-driven grouping of participants, while group + was closest to the corresponding average in the RYGB arm. Time points with insufficient available measurements of glycated haemoglobin $A_{1c}$ per group were omitted from display.

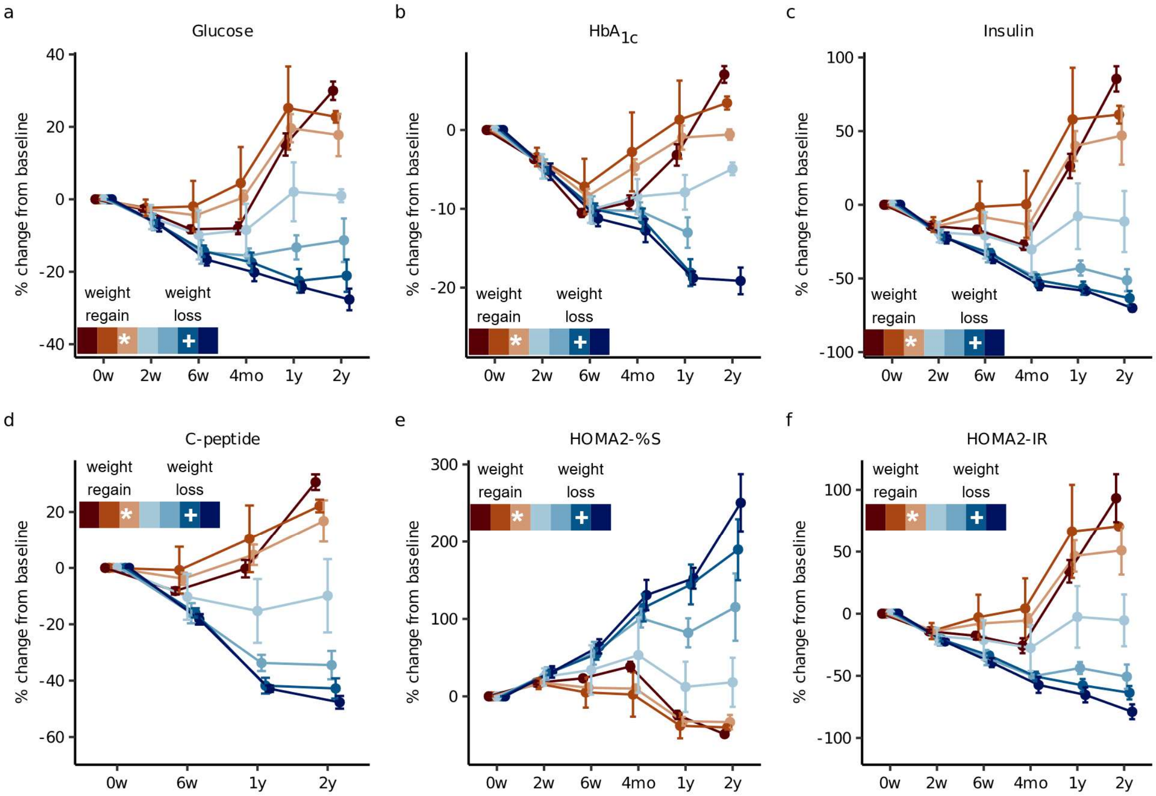


**Fig. S3. Weight loss explained the improvements in glycaemic traits following RYGB in participants with type 2 diabetes.** **a.** Fasted glucose. **b**. Glycated haemoglobin $A_{1c}$. **c.** Fasted insulin. **d**. C-peptide. **e**. Homeostasis Model Assessment estimate of insulin sensitivity (HOMA2-%S). **f**. Homeostasis Model Assessment estimate of insulin resistance (HOMA2-IR). The modelled trajectories of individual participants were expressed as % change from baseline, averaged within each of the seven groups shown in **Fig. 1b** and presented as mean ± SD. Per-arm average outcome trajectories could be assessed by visually comparing groups marked as * and + in the colour legend. Group * was closest to the average of weight trajectories in the VLED arm calculated without data-driven grouping of participants, while group + was closest to the corresponding average in the RYGB arm. Time points with insufficient available measurements of glycated haemoglobin $A_{1c}$ per group were omitted from display.

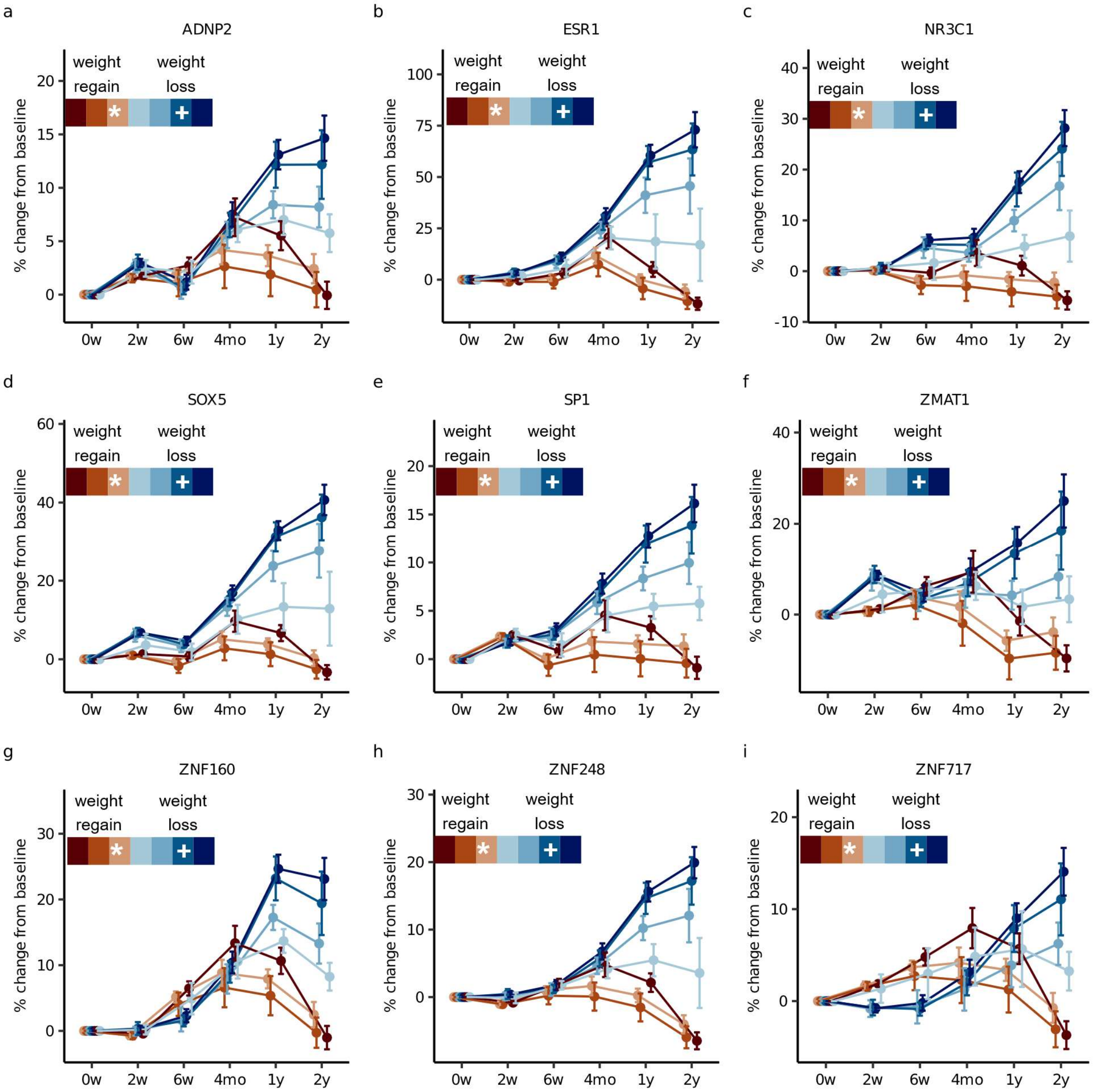


**Fig. S4. Weight loss explained the increase in expression of nine transcription factors involved in formation of mature adipocytes in subcutaneous adipose tissue after RYGB. a.** ADNP2 - ADNP homeobox 2, **b.** ESR1 - oestrogen receptor 1, **c**. NR3C1 - nuclear receptor subfamily 3 group C member 1, **d.** SOX5 - SRY-box transcription factor 5, **e**. SP1 - Sp1 transcription factor, **f.** ZMAT1 - zinc finger matrin-type 1, **g.** ZNF160 - zinc finger protein 160, **h.** ZNF248 - zinc finger protein 248, **i.** ZNF717 - zinc finger protein 717. The modelled trajectories of individual participants were expressed as % change from baseline, averaged within each of the seven groups shown in **Fig. 1b** and presented as mean ± SD. Per-arm average outcome trajectories could be assessed by visually comparing groups marked as * and + in the colour legend. Group * was closest to the average of weight trajectories in the VLED arm calculated without data-driven grouping of participants, while group + was closest to the corresponding average in the RYGB arm.

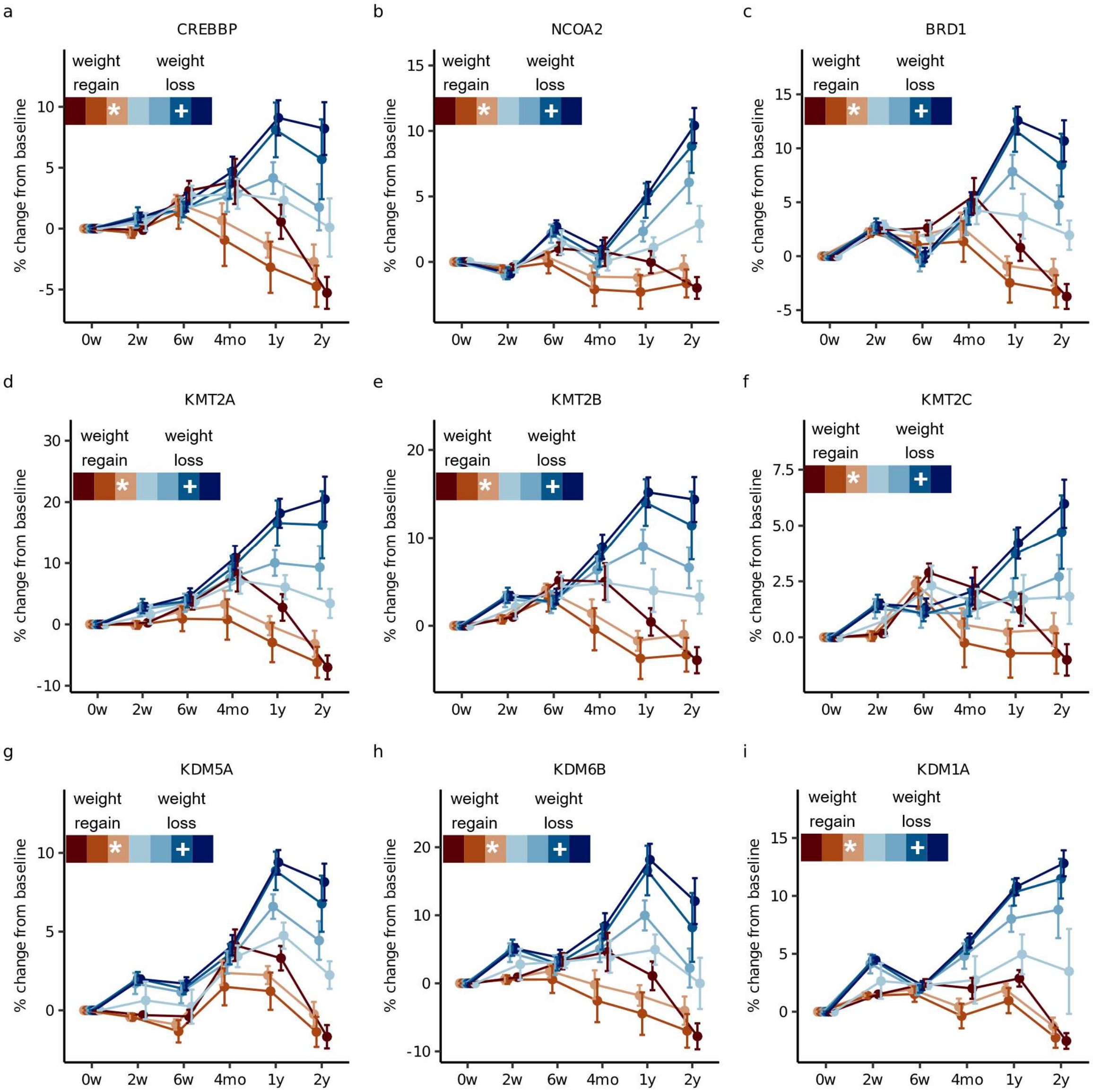


**Fig. S5. Weight loss explained the increase in expression of genes regulating chromatin accessibility in subcutaneous adipose tissue.** Representative examples of mRNAs that were selected at random among components of the pathway that were explained by weight loss: **a.** CREBBP - CREB binding lysine acetyltransferase, **b**. NCOA2 - nuclear receptor coactivator 2, **c**. BRD1 - bromodomain containing 1, **d.** KMT2A - lysine methyltransferase 2A, **e.** KMT2B - lysine methyltransferase 2B, **f.** KMT2C - lysine methyltransferase 2C, **g**. KDM5A - lysine demethylase 5A, **h**. KDM6B - lysine demethylase 6B, **i.** KDM1A - lysine demethylase 1A. The modelled trajectories of individual participants were expressed as % change from baseline, averaged within each of the seven groups shown in **Fig. 1b** and presented as mean ± SD. Per-arm average outcome trajectories could be assessed by visually comparing groups marked as * and + in the colour legend. Group * was closest to the average of weight trajectories in the VLED arm calculated without data-driven grouping of participants, while group + was closest to the corresponding average in the RYGB arm.

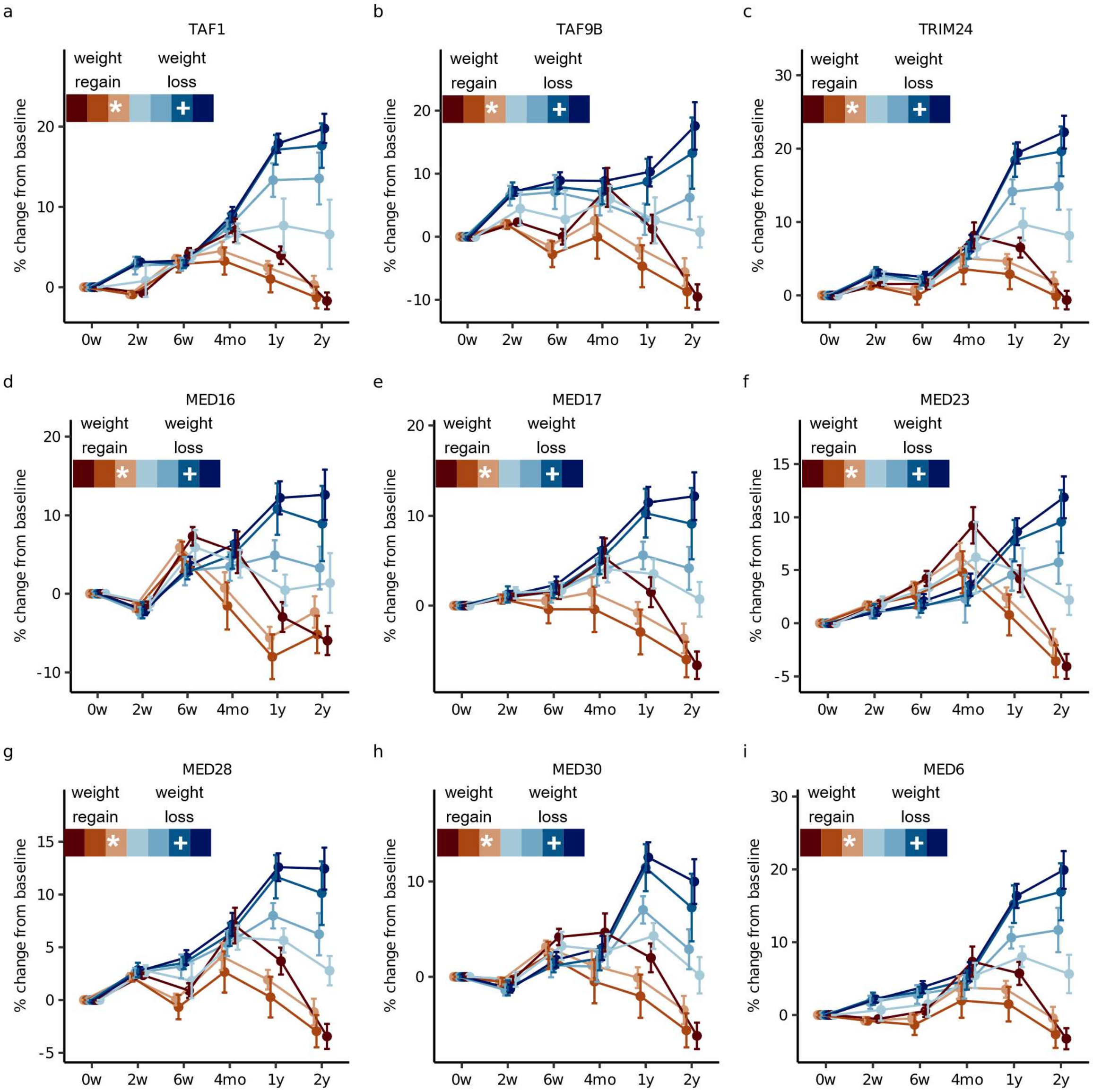


**Fig. S6. Weight loss explained the increase in generic transcription in subcutaneous adipose tissue after RYGB.** Representative examples of mRNAs that were selected at random among components of the pathway that were explained by weight loss: **a.** TAF1 - TATA-box binding protein associated factor 1, **b.** TAF9B - TATA-box binding protein associated factor 9b, **c.** TRIM24 - tripartite motif containing 24, **d.** MED16 - mediator complex subunit 16, **e**. MED17 - mediator complex subunit 17, **f**. MED23 - mediator complex subunit 23, **g.** MED28 - mediator complex subunit 28, **h.** MED30 - mediator complex subunit 30, **i.** MED6 - mediator complex subunit 6. The modelled trajectories of individual participants were expressed as % change from baseline, averaged within each of the seven groups shown in **Fig. 1b** and presented as mean ± SD. Per-arm average outcome trajectories could be assessed by visually comparing groups marked as * and + in the colour legend. Group * was closest to the average of weight trajectories in the VLED arm calculated without data-driven grouping of participants, while group + was closest to the corresponding average in the RYGB arm.

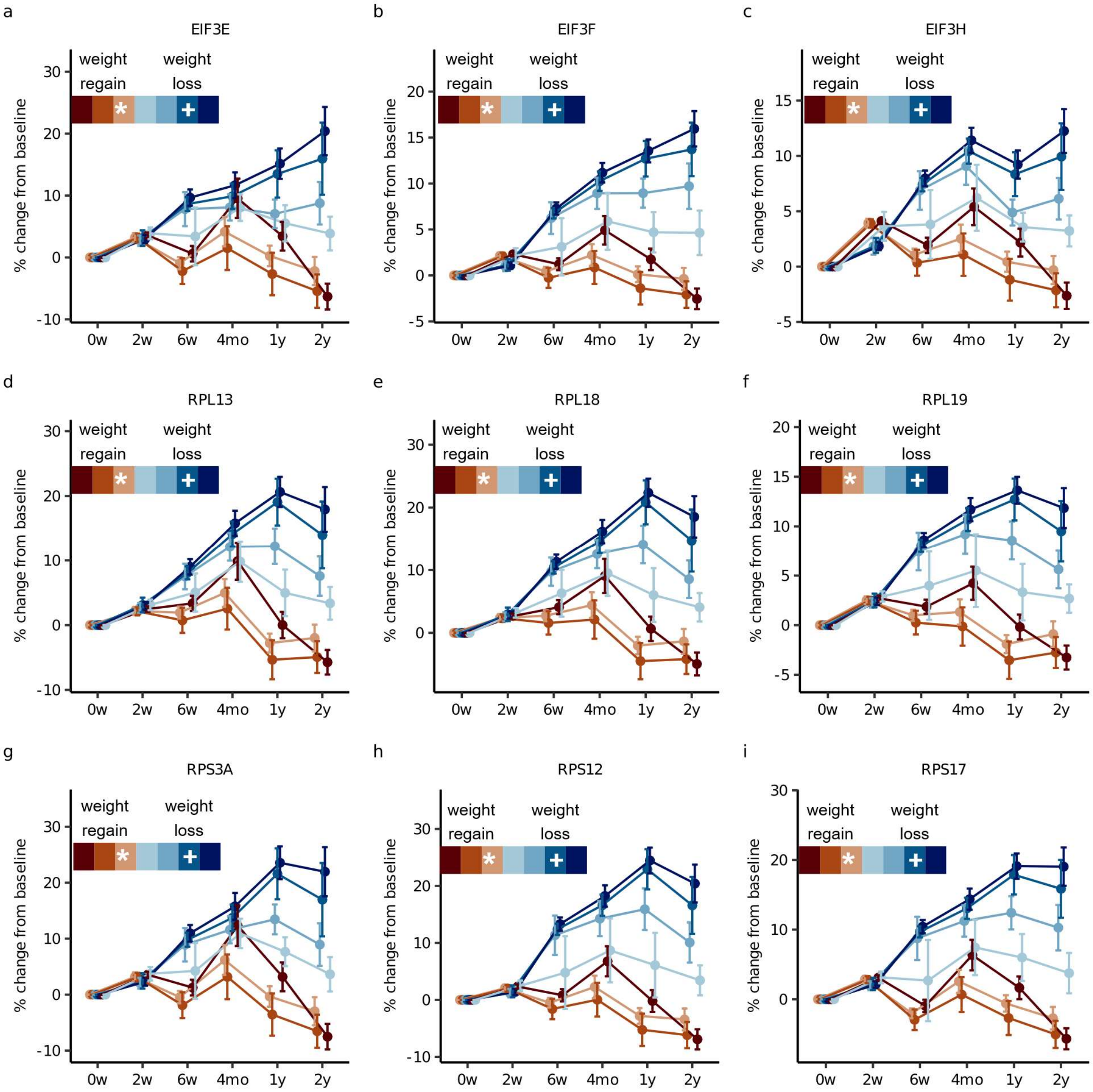


**Fig. S7. Weight loss explained the increase in translation in subcutaneous adipose tissue after RYGB.** Representative examples of mRNAs that were selected at random among components of the pathway that were explained by weight loss: **a.** EIF3E - eukaryotic translation initiation factor 3 subunit E, **b**. EIF3F - eukaryotic translation initiation factor 3 subunit F, **c**. EI3H - eukaryotic translation initiation factor 3 subunit H, **d**. RPL13 - ribosomal protein L13, **e.** RPL18 - ribosomal protein L18, **f.** RPL19 - ribosomal protein L19, **g**. RPS3A - ribosomal protein S3A, **h**. RPS12 - ribosomal protein S12, **i**. RPS17 - ribosomal protein S17. The modelled trajectories of individual participants were expressed as % change from baseline, averaged within each of the seven groups shown in **Fig. 1b** and presented as mean ± SD. Per-arm average outcome trajectories could be assessed by visually comparing groups marked as * and + in the colour legend. Group * was closest to the average of weight trajectories in the VLED arm calculated without data-driven grouping of participants, while group + was closest to the corresponding average in the RYGB arm.

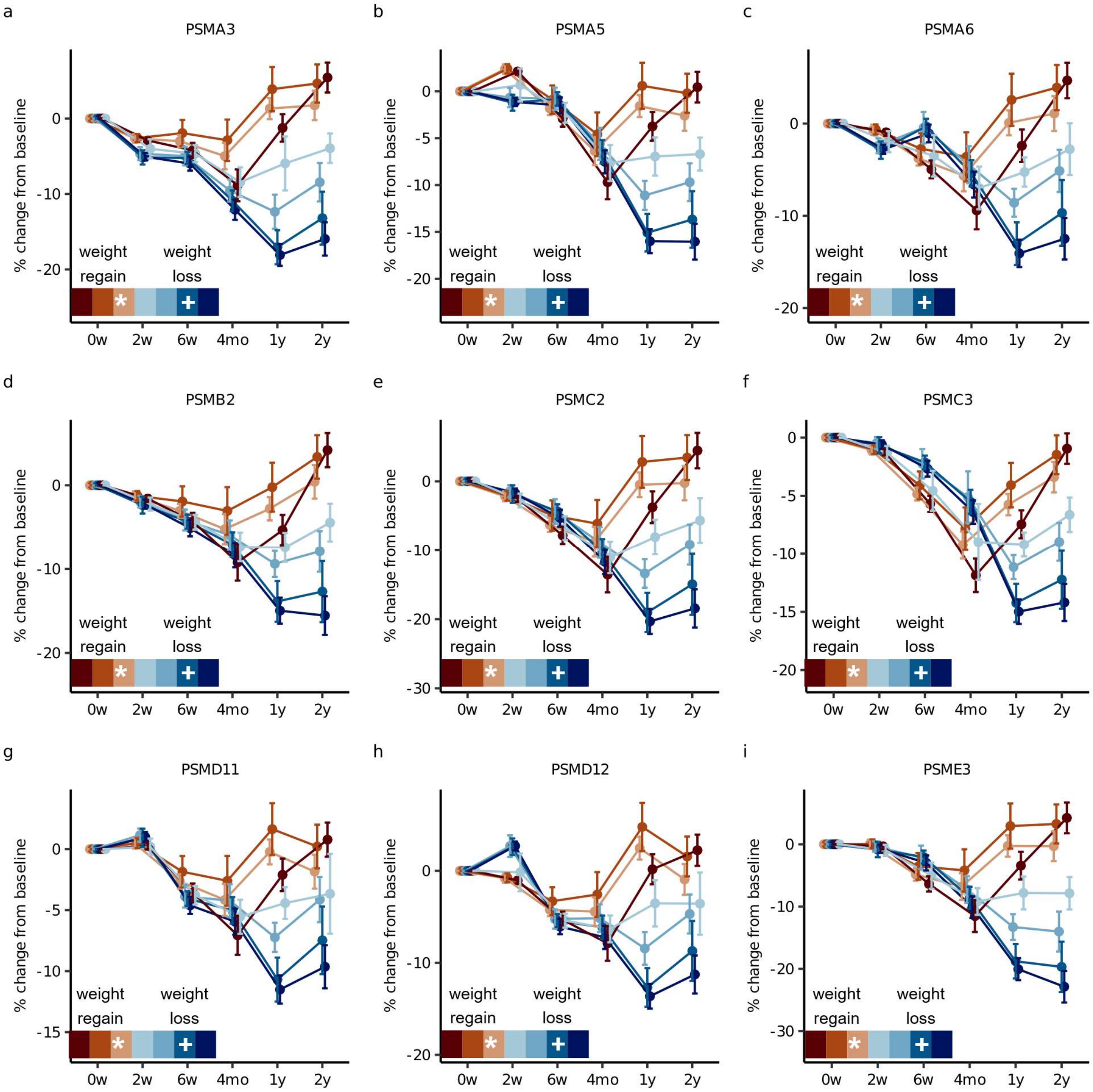


**Fig. S8. Weight loss explained the decrease in expression of proteasome components in subcutaneous adipose tissue after RYGB.** Representative examples of mRNAs that were selected at random among components of the proteasome that were explained by weight loss: **a.** PSMA3 - proteasome 20S subunit alpha 3, **b.** PSMA5 - proteasome 20S subunit alpha 5, **c.** PSMA6 - proteasome 20S subunit alpha 6, **d.** PSMB2 - proteasome 20S subunit beta 2, **e**. PSMC2 - proteasome 26S subunit, ATPase 2, **f.** PSMC3 - proteasome 26S subunit, ATPase 3, **g.** PSMD11 - proteasome 26S subunit, non-ATPase 11, **h.** PSMD12 - proteasome 26S subunit, non-ATPase 12, **i.** PSME3 - proteasome activator subunit 3. The modelled trajectories of individual participants were expressed as % change from baseline, averaged within each of the seven groups shown in **Fig. 1b** and presented as mean ± SD. Per-arm average outcome trajectories could be assessed by visually comparing groups marked as * and + in the colour legend. Group * was closest to the average of weight trajectories in the VLED arm calculated without data-driven grouping of participants, while group + was closest to the corresponding average in the RYGB arm.

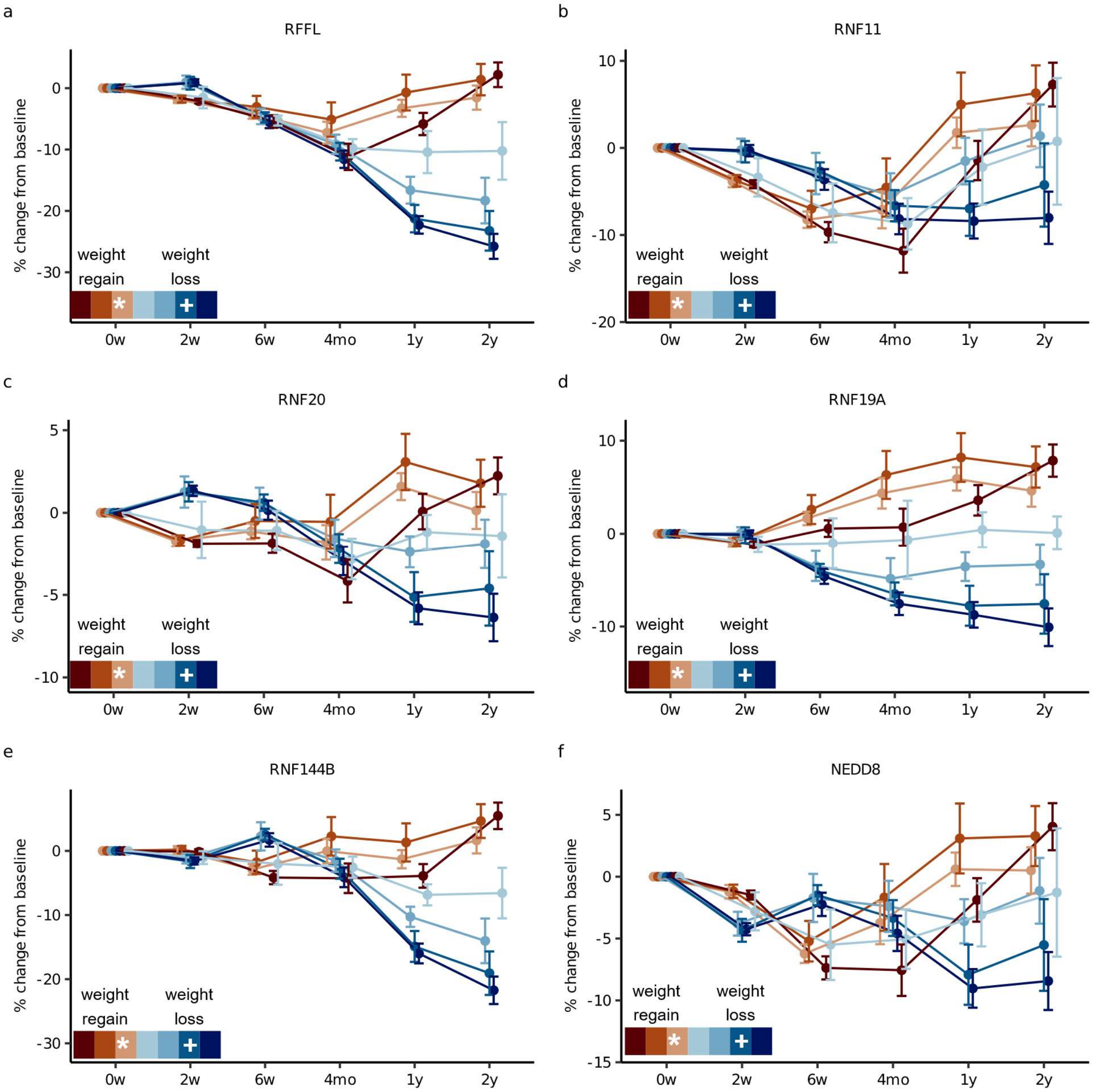


**Fig. S9. Weight loss explained the decrease in expression of ubiquitin-dependent protein degradation pathways in subcutaneous adipose tissue after RYGB.** Representative examples of mRNAs that were selected at random among components of the pathway that were explained by weight loss: **a.** RFFL - ring finger and FYVE like domain containing E3 ubiquitin protein ligase, **b.** RNF11 - ring finger protein 11, **c.** RNF20 - ring finger protein 20, **d.** RNF19A - ring finger protein 19A, RBR E3 ubiquitin protein ligase, **e.** RNF144B - ring finger protein 144B, **f.** NEDD8 - NEDD8 ubiquitin like modifier. The modelled trajectories of individual participants were expressed as % change from baseline, averaged within each of the seven groups shown in **Fig. 1b** and presented as mean ± SD. Per-arm average outcome trajectories could be assessed by visually comparing groups marked as * and + in the colour legend. Group * was closest to the average of weight trajectories in the VLED arm calculated without data-driven grouping of participants, while group + was closest to the corresponding average in the RYGB arm.

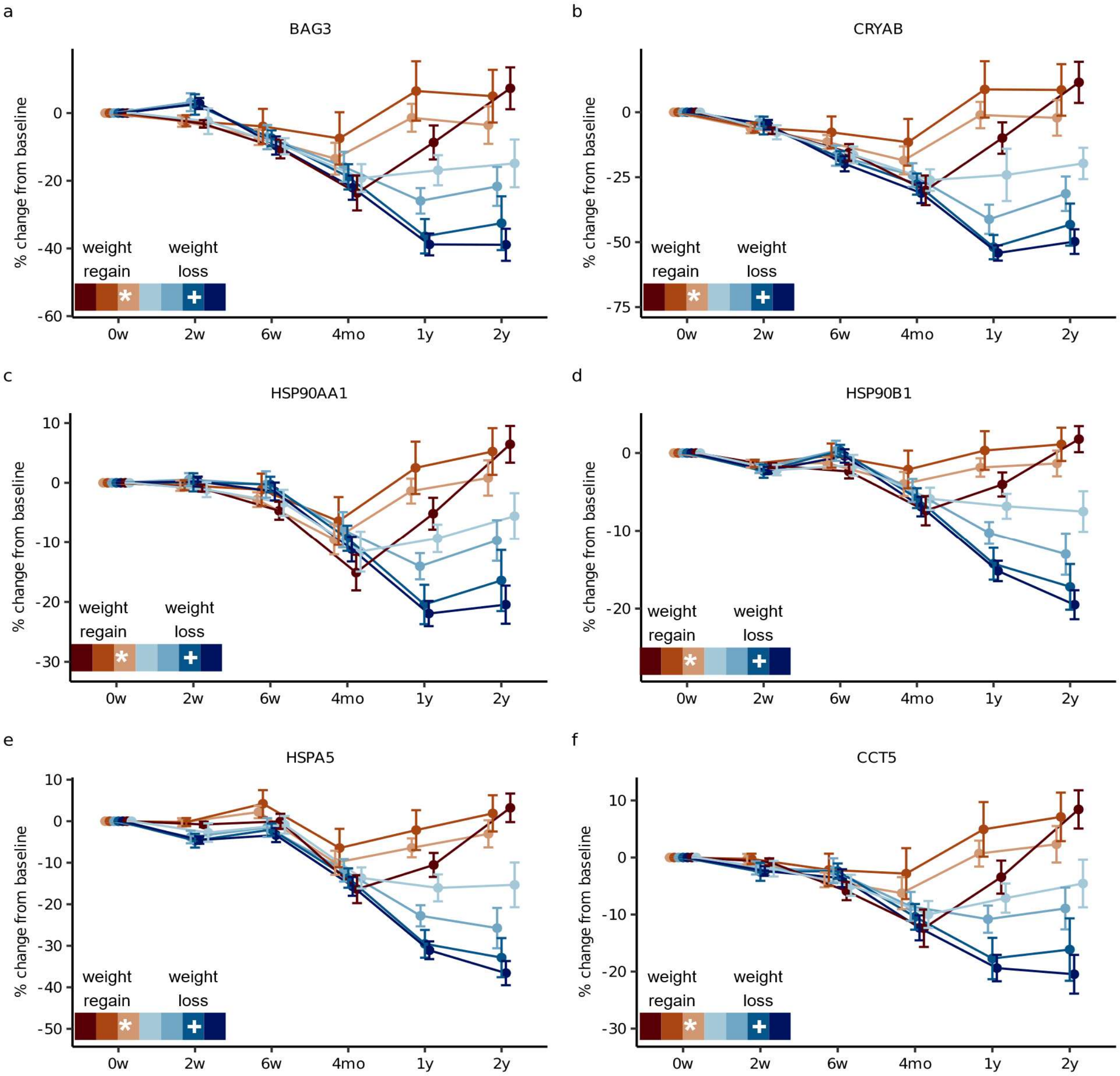


**Fig. S10. Weight loss explained the decrease in expression of chaperone and chaperonin genes in subcutaneous adipose tissue after RYGB.** Chaperone and chaperonin ensure correct folding of proteins and safeguard against protein misfolding and aggregation. Representative examples of mRNAs that were selected at random among components of the Unfolded Protein Response pathway that were explained by weight loss: **a.** BAG3 - BAG cochaperone 3, **b.** CRYAB - crystallin alpha B, **c.** HSP90AA1 - heat shock protein 90 alpha family class A member 1, **d.** HSP90B1 - heat shock protein 90 beta family member 1, **e.** HSPA5 - heat shock protein family A (Hsp70) member 5, **f.** CCT5 - chaperonin containing TCP1 subunit 5. The modelled trajectories of individual participants were expressed as % change from baseline, averaged within each of the seven groups shown in **Fig. 1b** and presented as mean ± SD. Per-arm average outcome trajectories could be assessed by visually comparing groups marked as * and + in the colour legend. Group * was closest to the average of weight trajectories in the VLED arm calculated without data-driven grouping of participants, while group + was closest to the corresponding average in the RYGB arm.

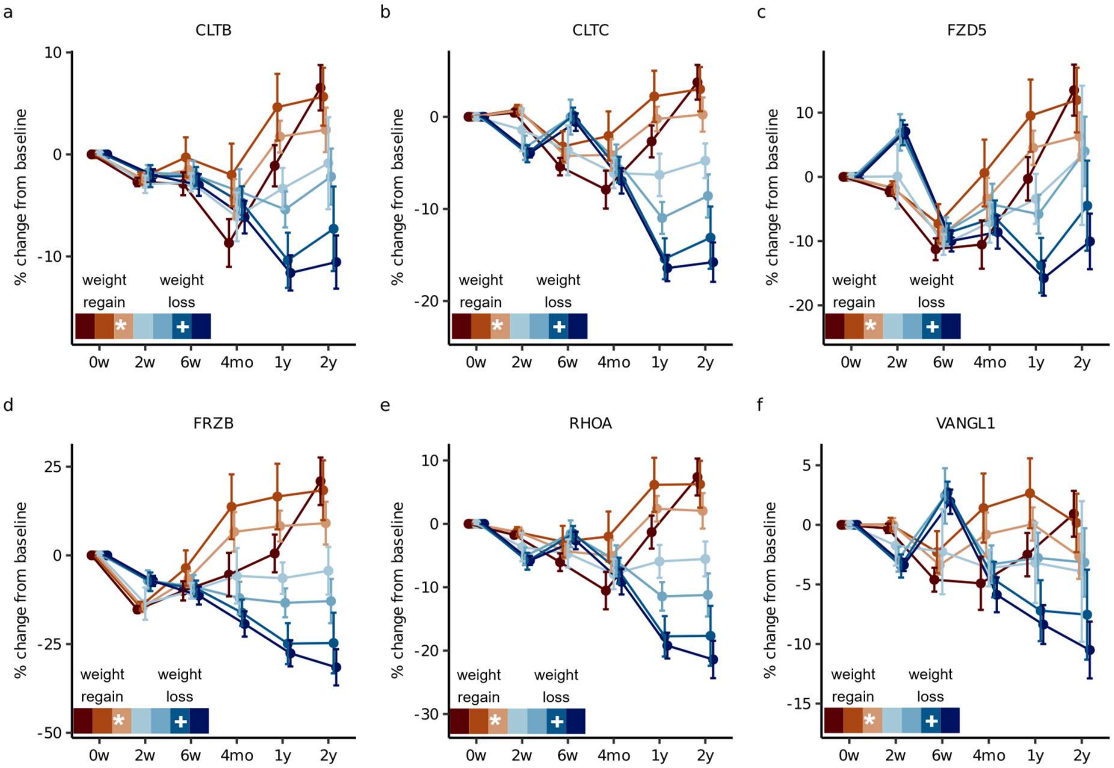


**Fig. S11. Components of the non-canonical Wnt signalling pathway in subcutaneous adipose tissue.** These mRNAs decreased after RYGB and were explained by weight loss. **a.** CLTB – clathrin light chain B. **b.** CLTC - clathrin heavy chain. **c.** FZD5 - frizzled class receptor 5. **d.** FRZB - frizzled related protein. **e.** RHOA - ras homolog family member A. **f.** VANGL1 - VANGL planar cell polarity protein 1. The modelled trajectories of individual participants were expressed as % change from baseline, averaged within each of the seven groups shown in **Fig. 1b** and presented as mean ± SD. Per-arm average outcome trajectories could be assessed by visually comparing groups marked as * and + in the colour legend. Group * was closest to the average of weight trajectories in the VLED arm calculated without data-driven grouping of participants, while group + was closest to the corresponding average in the RYGB arm.

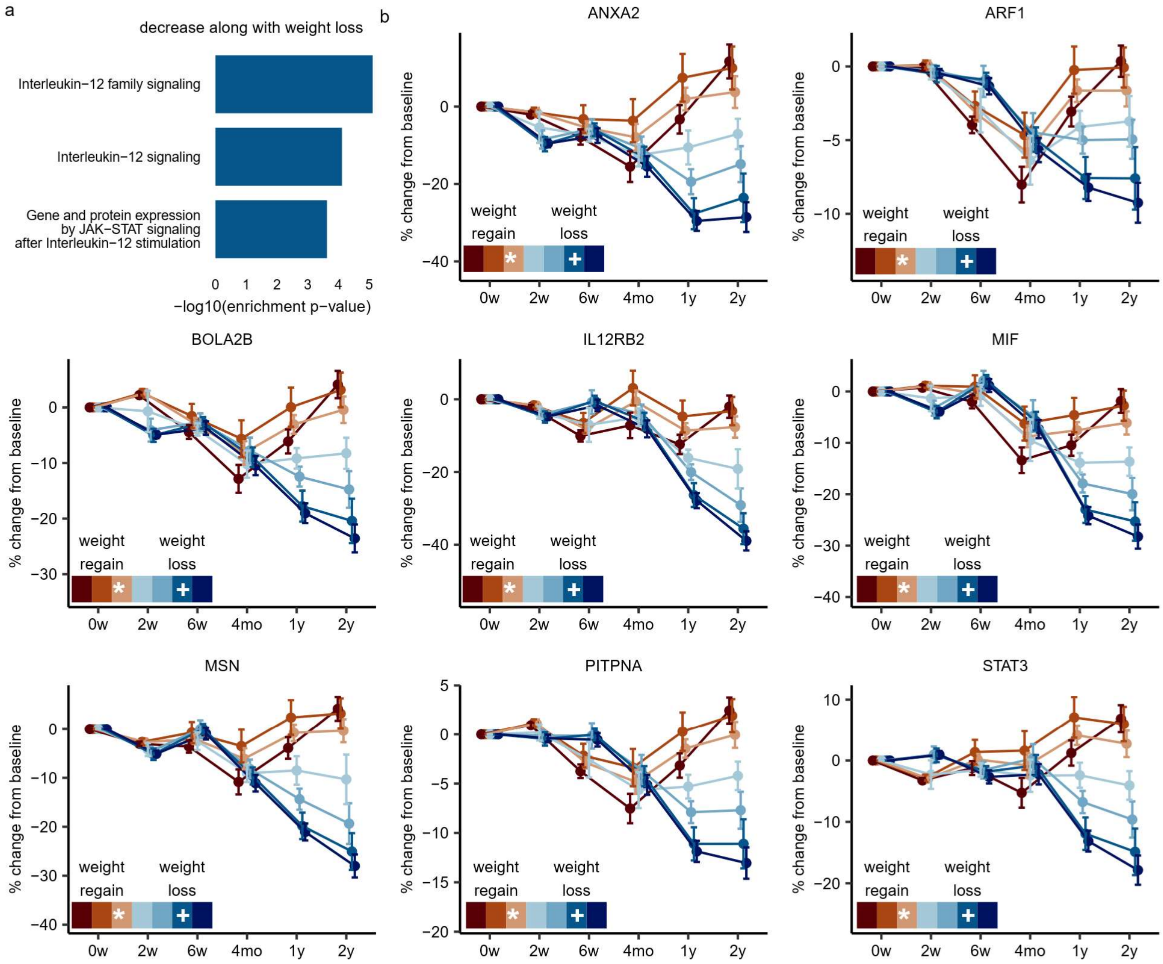


**Fig. S12. Weight loss explained the decrease in expression of interleukin-12 signalling pathways in subcutaneous adipose tissue after RYGB. a.** Reactome pathway terms for IL-12 signalling. **b.** Representative examples of mRNAs that were selected at random among components of interleukin-12 signalling that were explained by weight loss: ANXA2 - annexin A2; ARF1 - ARF GTPase 1; BOLA2B - bolA family member 2B; IL12RB2 - interleukin 12 receptor subunit beta 2; MIF - macrophage migration inhibitory factor; MSN - moesin; PITPNA - phosphatidylinositol transfer protein alpha; STAT3 - signal transducer and activator of transcription 3. The modelled trajectories of individual participants were expressed as % change from baseline, averaged within each of the seven groups shown in **Fig. 1b** and presented as mean ± SD. Per-arm average outcome trajectories could be assessed by visually comparing groups marked as * and + in the colour legend. Group * was closest to the average of weight trajectories in the VLED arm calculated without data-driven grouping of participants, while group + was closest to the corresponding average in the RYGB arm.

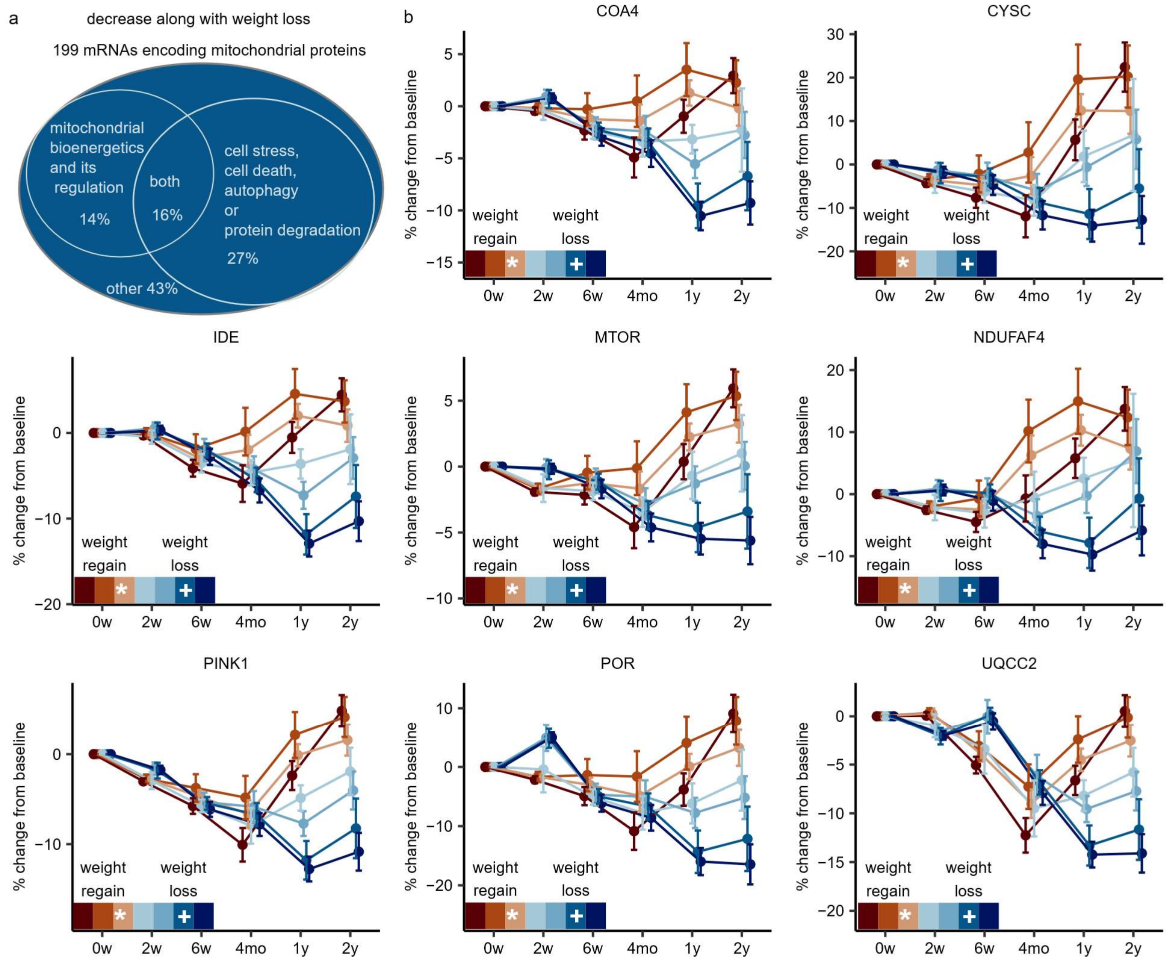


**Fig. S13. Weight loss explained the decrease in expression of a specific subset of mitochondrial pathways in subcutaneous adipose tissue after RYGB. a.** Weight loss affected some of the mRNAs encoding components of the mitochondrial respiratory chain and other proteins involved in generation of ATP or regulation thereof, also known as mitochondrial bioenergetics. However, a larger subset of the mRNAs encoded mitochondrial proteins participating in other pathways such as response to stress, cell death, protein degradation and autophagy. **b.** Representative examples of mRNAs that were selected at random among components of the generation of precursor metabolites and energy pathway that were explained by weight loss and whose protein products localize to the mitochondria: COA4 - cytochrome c oxidase assembly factor 4 homolog; CYSC - cytochrome c, somatic; IDE - insulin degrading enzyme; MTOR - mechanistic target of rapamycin kinase; NDUFAF4 - NADH:ubiquinone oxidoreductase complex assembly factor 4; PINK1 - PTEN induced kinase 1; POR - cytochrome p450 oxidoreductase; UQCC2 - ubiquinol-cytochrome c reductase complex assembly factor 2. The modelled trajectories of individual participants were expressed as % change from baseline, averaged within each of the seven groups shown in **Fig. 1b** and presented as mean ± SD. Per-arm average outcome trajectories could be assessed by visually comparing groups marked as * and + in the colour legend. Group * was closest to the average of weight trajectories in the VLED arm calculated without data-driven grouping of participants, while group + was closest to the corresponding average in the RYGB arm.

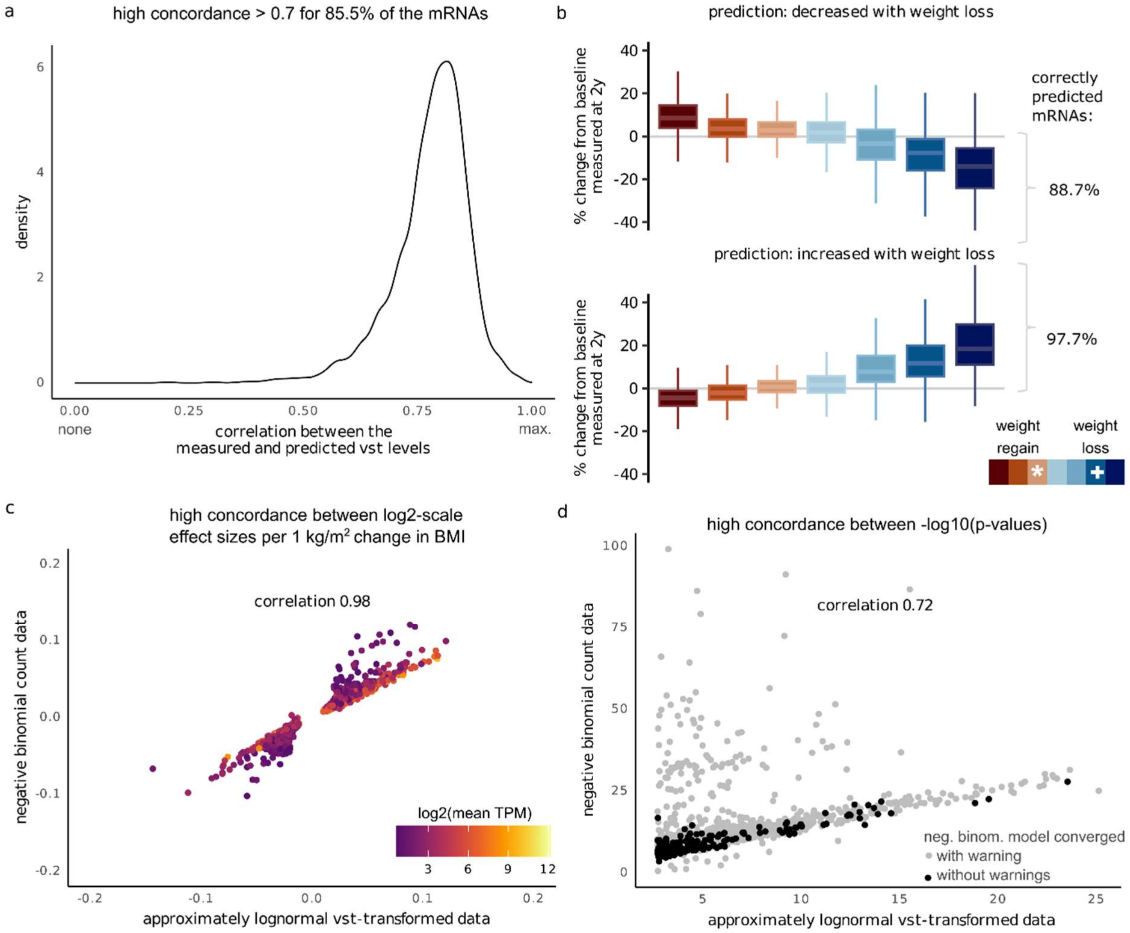


**Fig. S14. Technical quality of the predictions. a.** Predicted mRNA levels agreed with the measured levels for the majority of the 2,670 mRNAs that were explained by weight loss in subcutaneous adipose tissue (Table 1 in Data S1). Vst stands for variance-stabilising transformation. **b.** Sign error, i.e., incorrectly estimated directionality of changes with weight loss, was low. This could occur in asymmetric associations for weight loss vs regain and for mRNAs with native log2 scale coefficients closest to zero. The plots show the measured vs predicted directionality of change for the 2,670 mRNAs in subcutaneous adipose tissue (Table 1 in Data S1). For each mRNA, its changes in individual participants were averaged within each of the seven participant groups in **Fig. 1b.** Then the distributions of these changes for the 2,670 mRNAs were shown as median and interquartile range. The whiskers on the boxplots show 1.5 times the width of the interquartile range. Groups * and + were closest to the average weight trajectories in the VLED and RYGB arms, respectively, if such averages were calculated calculated without data-driven grouping of participants. **c.** Effect sizes and **d.** p-values estimated on vst and count data were overall consistent. Each point represents one mRNA in subcutaneous adipose tissue (Table 1 in Data S1). P-values were from likelihood ratio tests comparing models with and without individual weight trajectories. The discrepancies in effect sizes were observed for low-abundant mRNAs. This was expected because, by definition, variance-stabilising transformation is approximately log2 scale only for moderately and highly abundant mRNAs. Discrepancies for p-values were observed for mRNAs for which the negative binomial mixed effect regression converged with warnings, i.e., the likelihood and p-value estimates may be inaccurate.

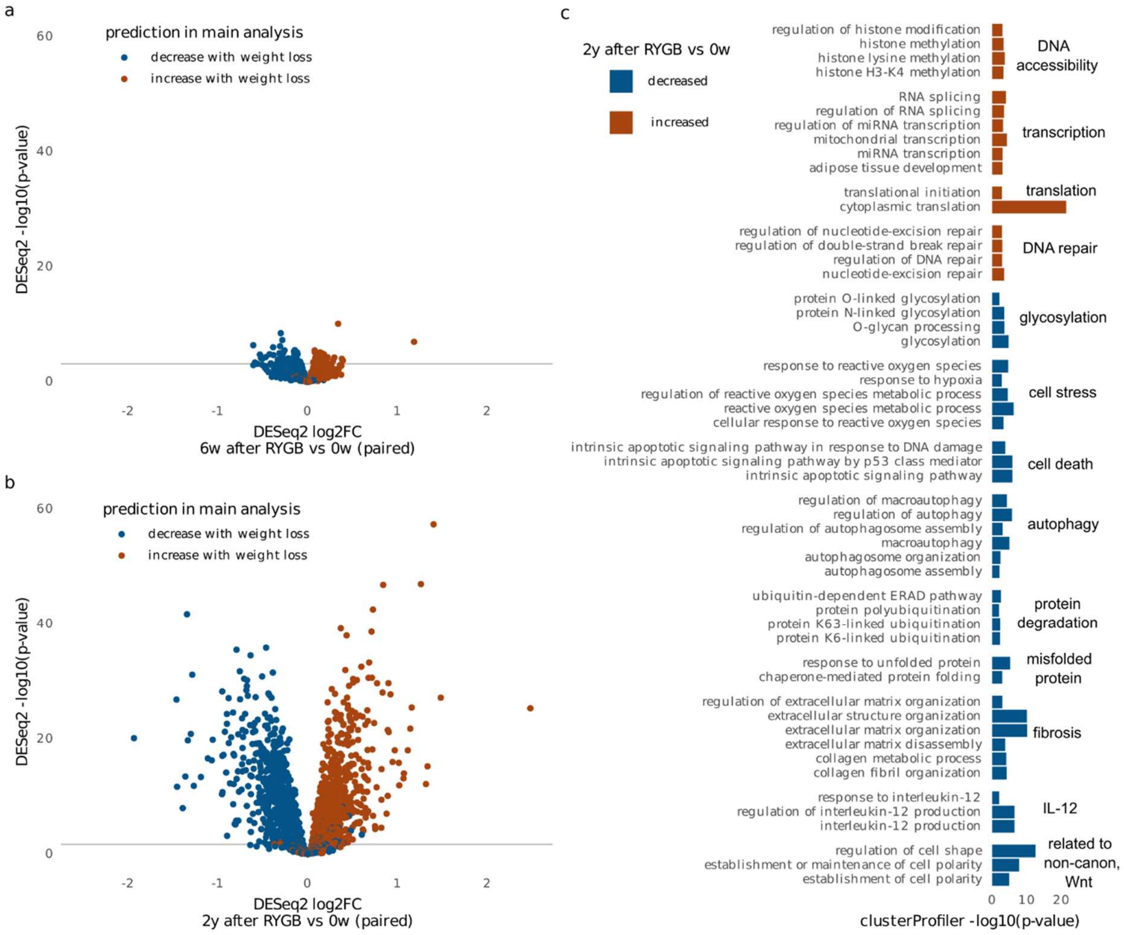


**Fig. S15. Results of the main analysis were reproduced in an independent validation analysis with a traditional method DESeq2.** The plots **a** and **b** show the predicted directionality of change for the 2,670 mRNAs that were explained by weight loss in subcutaneous adipose tissue (Table 1 in Data S1) in comparison to their within-participant changes in traditional analysis with DESeq2. One point was one mRNA. The plots show two time points in RYGB participants: **a.** 6 weeks when weight loss was emerging but still minimal**,** and **b.** 2 years when weight loss was maximal or plateaued. mRNAs above the grey horizontal lines were significant at FDR <5% in the traditional analysis. **c.** Pathways corresponding to main findings of the study were recapitulated in traditional analysis at 2 years after RYGB.
